# Beneficial Effects of Natural Anti-NMDAR1 Autoantibodies with Brain Function in Healthy Humans and Mice

**DOI:** 10.64898/2026.12.09.26370068

**Authors:** Melonie N. Vaughn, Alexandra Unapanta, Jenna M. DeWit, Tina Tebyanian, Susan B. Powell, Victoria B. Risbrough, Tyler Moore, Ruben Gur, Xianjin Zhou

**Affiliations:** Department of Psychiatry, University of California San Diego, La Jolla, California, CA 92093, United States of America; School of Biological Sciences, University of California San Diego, La Jolla, California, CA 92093, United States of America; VA Center of Excellence for Stress and Mental Health, VA San Diego Healthcare System, San Diego, California, United States of America; VA Mental Illness Research, Education, and Clinical Center, VA San Diego Healthcare System, San Diego, California, United States of America; Lifespan Brain Institute, Children’s Hospital of Philadelphia and Penn Medicine, University of Pennsylvania, Philadelphia, Pennsylvania, USA; Department of Psychiatry, Perelman School of Medicine, University of Pennsylvania, Philadelphia, Pennsylvania, USA

**Keywords:** Natural Anti-NMDAR1 Autoantibody, Cognitive Function, Hearing, Excitotoxicity, Aicda Mutant Mice, Prepulse Inhibition, Fear Conditioning

## Abstract

Natural anti-NMDAR1 autoantibodies are widely present in human blood with substantial variations in their levels, but their physiological functions and potential effects on brain function remain largely unknown. Recent human studies from our group and others have revealed potential neuroprotective associations between higher levels of circulating natural anti-NMDAR1 autoantibodies and several neurological and psychiatric outcomes, including reduced traumatic brain injury (TBI)-associated depression and PTSD symptoms, slower cognitive decline in Alzheimer’s disease, and less severe negative symptoms in schizophrenia. However, effects of these autoantibodies in healthy individuals remains unknown. Here, we examined natural anti-NMDAR1 autoantibodies in 1,340 healthy young Marines and found that higher autoantibody levels were significantly associated with greater overall cognitive efficiency (p = 0.006) and 2.76-fold higher odds of being without hearing loss (p = 0.047). In contrast, no significant associations were observed with a range of general physical traits, including height, weight, and blood pressure. Because natural anti-NMDAR1 autoantibodies in humans are predominantly of the IgM isotype, we immunized *Aicda* mutant mice to exclusively produce IgM anti-NMDAR1 autoantibodies. Mice with elevated IgM anti-NMDAR1 autoantibodies exhibited enhanced sensorimotor gating (p = 0.0025) and fear extinction recall (p =0.026). Together, these human and mouse experimental findings provide convergent evidence that naturally occurring anti-NMDAR1 autoantibodies may have beneficial effects on cognitive, auditory, and neurobehavioral functions, extending their potential significance beyond neurological and psychiatric disorders to brain function in otherwise healthy individuals. Importantly, these associations suggest that the autoantibodies are not inherently detrimental under physiological conditions, providing a human translational rationale for their further investigation as potential neuroprotective therapeutics.

## Introduction

Normal brain function depends on the precise regulation of neuronal signaling, synaptic plasticity, and neural network activity. Among the molecular systems underlying these processes, the N-methyl-D-aspartate receptor (NMDAR) plays a central role in coordinating synaptic transmission, neuronal excitability, and activity-dependent plasticity, thereby contributing to diverse brain functions, including cognition, sensory processing, and adaptive behaviors. NMDAR-mediated signaling is essential for synaptic strengthening and circuit refinement; however, excessive or dysregulated NMDAR activation can trigger excitotoxic pathways ^1, 2^ that contribute to neuronal injury in a broad range of neurological and psychiatric disorders. Thus, maintaining an appropriate balance between NMDAR-dependent physiological signaling and excitotoxic vulnerability is critical for normal brain function.

High titers of IgG autoantibodies against the NMDAR1 subunit (anti-NMDAR1 autoantibodies) in the brain are a hallmark of anti-NMDAR encephalitis, a disorder characterized by psychosis, memory impairment, and other psychiatric and neurological symptoms^3^. In contrast, naturally occurring anti-NMDAR1 autoantibodies are present at varying levels in the blood of virtually all individuals ^4-6^. We previously quantified blood natural anti-NMDAR1 autoantibodies in 1,025 Marines and found that higher autoantibody levels were associated with reduced severity of TBI-associated depression and post-traumatic stress disorder (PTSD) symptoms ^6^. In an independent Alzheimer’s disease cohort, we further demonstrated that higher levels of blood natural anti-NMDAR1 autoantibodies were associated with slower cognitive decline ^5^. Consistent with these observations, previous studies have reported that schizophrenia patients who are seropositive for anti-NMDAR1 autoantibodies exhibit less severe negative symptoms and better social functioning compared with seronegative patients ^7, 8^.

Together, these findings raise the possibility that naturally occurring anti-NMDAR1 autoantibodies may confer resilience against a range of brain disorders. However, whether natural anti-NMDAR1 autoantibodies may have beneficial or potentially detrimental to brain function in otherwise healthy individuals remain unknown^9, 10^. This question is particularly important because, despite evidence of neuroprotective effects under pathological conditions, NMDAR1 is essential for normal synaptic transmission and cognitive function, raising the possibility that antibodies targeting this receptor could also alter normal brain physiology. Establishing their effects and safety under physiological conditions is therefore critical to evaluating their potential as a novel class of neuroprotective therapeutics.

Here, we expanded our human cohort to 1,340 Marines and investigated the associations between blood natural anti-NMDAR1 autoantibody levels and cognitive performance assessed using the University of Pennsylvania Computerized Neurocognitive Battery (UPenn CNB), as well as hearing loss. We found that higher levels of blood natural anti-NMDAR1 autoantibodies were associated with enhanced cognitive performance, providing direct evidence for a potential pro-cognitive effect of these naturally occurring antibodies in humans, as well as higher odds of being free from hearing loss. In humans, natural autoantibodies are mostly IgM isotype with minor portion of IgA and IgG3 ^11, 12^. To investigate whether IgM anti-NMDAR1 autoantibodies may produce beneficial effects on brain function, we took advantage of activation-induced cytidine deaminase (*Aicda*) deficiency that prevents immunoglobulin class switching ^13^. We generated mice producing exclusively IgM anti-NMDAR1 autoantibodies in the absence of IgG and IgA isotypes. These mice exhibited enhanced sensorimotor gating and memory performance, providing experimental evidence supporting the beneficial effects of natural anti-NMDAR1 autoantibodies on brain function suggested by our human association studies. The mouse experiments and behavioral findings were previously reported in preprint ^14^; the present manuscript extends that work by integrating the mouse results with analyses from the human MRS-II cohort.

## Materials and Methods

### Human plasma samples

All data and samples (n=1,340) were obtained from three all-male infantry battalions participating in the Marine Resiliency Study II (MRSII) before deployment ^15, 16^. Marines completed the University of Pennsylvania Computerized Neurocognitive Battery (UPenn CNB), provided plasma samples, and underwent a clinical interview to document any previous history of traumatic brain injuries (TBI) ^17^. Age, education level, and symptoms of depression, post-traumatic stress disorder (PTSD), and anxiety were also assessed using the Beck Depression Inventory-II (BDI-II), Clinician-Administered PTSD Scale for DSM-IV (CAPS-IV), and Beck Anxiety Inventory (BAI), respectively ^6^. Marines also completed hearing assessments (ability to hear 500, 1000, 3000 and 6000 Hz tones at 35 dB with each ear). Hearing was classified as normal at a given frequency if the participant could hear the tone and as hearing loss if the participant could not hear the tone. All young Marines (mostly ages 20-23) were pre-screened by the U.S. Navy or Marine Corps to exclude major physical or mental health conditions that would preclude recruitment or participation. Study procedures were approved by the Institutional Review Boards of the University of California, San Diego, the Veterans Affairs San Diego Research Service (IRB: H120090 and H180112), and the Naval Health Research Center.

### Autoantibody quantification in human plasma

Quantification of plasma natural anti-NMDAR1 autoantibodies was conducted as described in our previous studies^4-6^. Quantification data for most of these plasma samples (n=1,025) have been previously reported in studies investigating potential neuroprotective effects of natural anti-NMDAR1 autoantibodies^6^. An additional >300 plasma samples were subsequently quantified and combined with the previously reported dataset, resulting in a total sample size of n=1,340 plasma samples for cognitive studies of natural anti-NMDAR1 autoantibodies.

### Mouse strain

*Aicda* homozygous mice (B6.129P2-*Aicda^tm1(cre)Mnz^*/J; JAX), backcrossed to C57 BL/6 background for 11 generations, were purchased from Jackson Labs (Bar Harbor, ME) at 8 weeks of age and housed in a climate-controlled animal colony with a reversed day/night cycle. Food (Harlan Teklab, Madison, WI) and water were available *ad libitum*, except during behavioral testing. Active immunization was conducted after a week of acclimation. Blood was taken from mouse tail-vein one month after immunization to detect production of IgM anti-NMDAR1 autoantibodies. Behavioral testing began one week after blood collection. All testing procedures were approved by UCSD Animal Care and Use Committee (S09179) prior to the onset of the experiments. Mice were maintained in American Association for Accreditation of Laboratory Animal Care approved animal facilities at UCSD campus. These facilities meet all Federal and State requirements for animal care.

### Active immunization

Active immunization of *Aicda* homozygous mutant mice was conducted as described in our previous publication ^18^. Peptide P2 (TIHQEPFVYVKPTMSDGTCK), located in the ligand binding domain of mouse NMDAR1, was synthesized by *Biomatik*. *Mycobacterium tuberculosis*, H37 Ra (Difco) and Incomplete Freund’s Adjuvant (Bacto) were purchased for active immunization.

#### Mouse Cohort 1

Complete Freund’s Adjuvant (CFA) was used for immunization of mouse cohort 1. P2 peptide was dissolved in PBS at a concentration of 4 mg/ml. An equal volume of the P2 solution was thoroughly mixed with complete Freund’s adjuvant (containing 4 mg/ml desiccated *M. tuberculosis*, H37 Ra in Incomplete Freund’s Adjuvant) to generate a thick emulsion. Twenty mice were injected with 100 µl of emulsion subcutaneously divided equally at 2 sites on mouse flank. For the injection of 20 control mice, the same emulsion was generated but without the P2 peptide.

#### Mouse Cohort 2

Incomplete Freund’s Adjuvant was used for immunization of mouse cohort 2. No Mycobacterium tuberculosis H37Ra was included in the emulsion. A total of 20 mice received emulsion containing the P2 antigen, and 20 control mice received emulsion without the P2 antigen.

#### Mouse Cohort 3

Complete Freund’s Adjuvant was used for immunization of mouse cohort 3; however, the CFA formulation contained only 50% of the standard amount of Mycobacterium tuberculosis H37Ra (2 mg/mL desiccated M. tuberculosis H37Ra in Incomplete Freund’s Adjuvant). Thirty-three mice received emulsion containing the P2 antigen, and 29 control mice received emulsion without the P2 antigen.

### Quantification of mouse anti-NMDAR1 autoantibody isotypes

IgM and IgG isotypes of anti-NMDAR1 autoantibodies were quantified using our recently developed immunoassay ^4^ with some modifications. Protein AG (Prospec, cat. PRO-646-B) was incubated for 1 hour at room temperature with either Rabbit anti-mouse IgM (Jackson ImmunoResearch, 315-005-020) or Rabbit anti-mouse IgG (Jackson ImmunoResearch, 315-005-008). After this incubation, 4 μl of rabbit serum (Jackson ImmunoResearch, 011-000-120) was added to saturate all remaining Protein AG binding sites. In parallel, the NMDAR1-GLUC probe was incubated with 2 μl of mouse serum, along with diluted goat serum used as the background for the negative control. Seven microliters of the Protein-AG/antibody suspension were added to 5 μl of the mouse serum/NMDAR-GLUC mixture and incubated for 1.5 hours at room temperature. Positive mouse serum samples with different levels of IgM or IgG anti-NMDAR1 autoantibodies were used as positive controls and references for normalization between different 96-well plates (Greiner 96-well Flat Bottom Black Polystyrene plate, Cat. No.: 655097). Each mouse serum sample was supplemented with the same amount of goat serum as in the negative control for the immunoassay. *Gaussia* luciferase substrate (ThermoFisher, cat. 16160; Pierce™ *Gaussia* Luciferase Glow Assay Kit) was used for quantification on Tecan Spark plate reader. After subtracting the Relative Light Units (RLU) of the negative control, the remaining RLU will be the levels of anti-NMDAR1 autoantibodies in individual samples.

### Prepulse inhibition

Mouse acoustic startle reactivity and prepulse inhibition (PPI) were measured with startle chambers (SR-LAB, San Diego Instruments, San Diego, CA) as described in our previous publications ^18, 19^. Prepulse inhibition was assessed across 3 different prepulse intensities (4, 8, 16 dB above 65 dB background) preceding an acoustic startle pulse (120 dB, 40 ms) by 100 ms. Startle reactivity to prepulse trials (startle response to the 120 dB pulse that followed the prepulse) are then compared to startle reactivity to the 120 dB pulse when given without a preceding prepulse (pulse alone trial). For each prepulse intensity, %PPI is measured by the formula: 100-(average startle response in prepulse trials/average startle response to pulse alone trials)*100).

### Fear conditioning

Fear conditioning procedures followed previously published protocols ^18, 20, 21^ and were conducted in four automated conditioning chambers (Med Associates Inc., St. Albans, VT). Freezing behavior was quantified using Video Freeze software (Med Associates Inc.) with a motion index threshold of 30 frames and a minimum freeze duration of 18 frames ^22^. The foot shock unconditioned stimulus (US) was delivered through 36 stainless steel floor rods.

#### Day 1 – Acquisition

After a 60 min habituation period in an adjacent room, mice were placed into the conditioning chamber. Following a 2-min acclimation period, mice received five tone shock pairings consisting of a 20 sec tone (CS; 75 dB, 4 kHz) co-terminating with a 1 sec, 0.7 mA foot shock (US). Inter-trial intervals were 40 sec. Freezing was scored during each tone and during the 40 sec post-shock interval. Mice were returned to their home cages 40 sec after the final shock. Chambers were cleaned with 70% ethanol between sessions.

#### Day 2 – Context Memory

Mice were re-exposed to the original conditioning chamber under identical contextual conditions (e.g. shock grids, 70% EtOH, lights on). After placement in the chamber, freezing was recorded for 16 min in the absence of tones or shocks. Contextual memory was quantified as freezing during the first 4 minutes of re-exposure.

#### Day 3 – Cued Fear and Extinction

To minimize contextual cues, chamber context was altered across tactile (solid Plexiglas floor), olfactory (1% almond extract in 30% EtOH for cleaning), and visual (lights off) dimensions. After a 2-min acclimation period without tones (“pre-tone”), mice were presented with 32 CS tones to assess cued fear and extinction learning with 45 sec inbetween each tone presentation. Cued memory was quantified as freezing during the first CS presentation (CS1).

#### Day 4 – Extinction Recall

Twenty-four hours after extinction training, mice were returned to the altered context. Following a 2-min acclimation period without tone presentation, 12 conditioned stimulus (CS) tones were presented to evaluate recall of extinction learning. Extinction recall was quantified as freezing during the first CS presentation (CS1).

### Statistical analysis

#### Statistical analysis of human cognitive outcomes

The primary hypotheses examined the main effects of plasma anti-NMDAR1 autoantibody levels and their interactions with a history of TBI across the University of Pennsylvania Computerized Neurocognitive Battery (Penn CNB) outcomes. Each cognitive test provided measures of accuracy and reaction time. For each test, overall accuracy and inverse reaction time (reaction time multiplied by −1, such that higher values indicate faster responses) were standardized as z-scores. Overall cognitive efficiency was then calculated by combining the standardized accuracy and inverse reaction time scores. TBI history was effect-coded using sum-to-zero contrasts (contr.sum), such that model coefficients represented deviations from the overall sample mean rather than comparisons with a reference group. Three models with progressively more extensive covariate adjustment were compared. Distribution of age, years of education, depression scores, anxiety scores, and PTSD symptom scores can be found in Supplemental Figure 1. Model 1 included age as a covariate; Model 2 included both age and education; and Model 3 additionally adjusted for depression, anxiety, and PTSD scores. All analyses were conducted using generalized additive models (GAMs) to account for potential nonlinear relationships between covariates and cognitive outcomes. Autoantibody levels were square-root transformed to improve distributional properties and linearity of associations, as assessed by effective degrees of freedom (edf) values approaching 1 in GAMs. Residual distributions for all outcomes were evaluated for deviations from normality, with acceptable skewness and kurtosis defined as absolute values <1. To complement analyses treating autoantibody levels as a continuous variable, autoantibody levels were additionally categorized as a categorical factor to evaluate the robustness of continuous associations. Subjects in the top quartile of autoantibody levels were defined as the “high” group, while the remaining 75% were classified as the “low” group, as described previously ^5, 6^. Multiple comparisons across highly correlated cognitive outcomes were adjusted using false discovery rate (FDR) correction.

#### Statistical analysis of human hearing outcomes

Marines were assessed for their ability to hear tones at 500, 1,000, 3,000, and 6,000 Hz at 35 dB in each ear. Hearing status at each frequency was recorded as a binary outcome (normal hearing or hearing loss). A subject was classified as having hearing loss at a given frequency if hearing loss was detected in either ear. An overall composite hearing-loss binary outcome was also generated, with subjects classified as having hearing loss if impairment was detected at any of the four frequencies. Separate binary logistic regression models were performed to evaluate the association between square-root transformed anti-NMDAR1 autoantibody levels and hearing loss at each of the four frequencies (500, 1,000, 3,000, and 6,000 Hz), as well as the overall composite binary hearing-loss outcome. TBI history, age, and the interaction between autoantibody levels and TBI history were included in the models to assess whether the association between autoantibody levels and hearing outcomes differed according to TBI history. TBI history was coded using sum-to-zero contrasts, such that the autoantibody coefficient represents the average effect across TBI history groups. Predicted probabilities of normal hearing were estimated across the range of autoantibody levels. False discovery rate (FDR) correction was applied to account for multiple comparisons across hearing frequencies.

#### Statistical analysis of mouse behavioral data

Analysis of variance (ANOVA) with anti-NMDAR1 autoantibody and sex as between-subjects factors and block and prepulse intensity as within-subjects factors was performed on the %PPI data. For fear conditioning, ANOVA was conducted with anti-NMDAR1 autoantibody and sex as between-subjects factors and CS or time block as a within-subject factor for freezing percentages. When there is no sex interaction, both sexes were combined for analysis. *Post hoc* pairwise comparisons were conducted using Bonferroni correction. The alpha level was set to 0.05

## Results

### Human cognitive association

After quantifying plasma natural anti-NMDAR1 autoantibody levels in 1,340 healthy young Marines, we examined their associations with cognitive performance using three complementary models. Model 2 (Table 1), adjusted for age and education, was designated as the primary model because our previous findings indicate that higher autoantibody levels are associated with lower depression and PTSD symptom severity^6^, suggesting that psychiatric symptoms may lie along a pathway through which autoantibodies exert protective effects on brain function. Adjusting for these symptoms could therefore constitute overadjustment, attenuating or obscuring the total association between autoantibody levels and cognitive performance by statistically controlling for effects potentially mediated through this pathway. Model 1 (Supplemental Table 1) was adjusted for age only, whereas Model 3 (Supplemental Table 2) was adjusted for age and education and additionally incorporated psychiatric scores to examine whether autoantibody levels retained associations with cognitive performance independent of their potential effects mediated through psychiatric symptoms. No associations across individual cognitive tests survived FDR correction. Nevertheless, the direction of effect was remarkably consistent: 23 of 25 measures (92%), with the exceptions of PMAT accuracy and PCET reaction time (Table 1), showed associations in the direction of better performance at higher autoantibody levels (positive associations with accuracy and negative associations with reaction time). This directional consistency was observed regardless of statistical significance and provides supportive, albeit exploratory, evidence for a broadly favorable association between autoantibody levels and cognitive performance. Furthermore, analyses accounting for TBI history showed that the negative association between autoantibody levels and PCET reaction time was also evident among Marines without a history of TBI (Supplemental Figure 2). Together, these findings suggest that potential cognitive benefits associated with natural anti-NMDAR1 autoantibodies may be modest but broadly distributed across cognitive domains, rather than restricted to specific neurocognitive functions. Accordingly, subsequent analyses focused on composite measures of overall accuracy, overall inverse reaction time, and overall efficiency to improve sensitivity for detecting subtle global cognitive associations.

**Table 1.** GAM Coefficients for Autoantibody, TBI, and Cognitive Outcomes.

| **Outcome** | **Autoantibody** | **TBI** | **Interaction** |
|---|---|---|---|
| CPF_Accuracy | 0.894 (0.224) | -0.035 (0.892) | -0.168 (0.819) |
| CPW_Accuracy | 0.403 (0.527) | -0.384 (0.084)<sup>+</sup> | 1.184 (0.063)<sup>+</sup> |
| MEDF_Accuracy | 0.729 (0.291) | -0.237 (0.327) | 0.788 (0.255) |
| SVOLT_Accuracy | 0.098 (0.829) | -0.028 (0.858) | 0.220 (0.628) |
| PCET_Accuracy | 0.153 (0.295) | -0.069 (0.174) | **0.295 (0.042)\*** |
| CPT_Accuracy | 0.240 (0.893) | 0.238 (0.704) | -0.514 (0.774) |
| PMAT_Accuracy | -0.520 (0.359) | **0.623 (0.002)\*\*** | **-1.448 (0.011)\*** |
| SLNB_Accuracy | 0.889 (0.076)<sup>+</sup> | 0.200 (0.252) | -0.440 (0.378) |
| GNG_Accuracy | **4.258 (0.018)\*** | 0.005 (0.993) | 0.804 (0.656) |
| SPVRT_Accuracy | 3.269 (0.365) | -0.257 (0.839) | -0.507 (0.889) |
| ER40_Accuracy | 0.113 (0.818) | -0.030 (0.862) | -0.126 (0.799) |
| SCTAP_Total | 4.217 (0.150) | -0.976 (0.341) | 2.996 (0.307) |
| MPRAXIS_Efficiency | 0.024 (0.075)<sup>+</sup> | 0.004 (0.383) | -0.004 (0.782) |
| CPF_RT | -60.380 (0.280) | 16.078 (0.412) | -38.917 (0.487) |
| CPW_RT | -82.998 (0.067)<sup>+</sup> | 24.826 (0.116) | -65.717 (0.146) |
| MEDF_RT | -200.437 (0.086)<sup>+</sup> | 30.824 (0.449) | 13.549 (0.907) |
| SVOLT_RT | -69.734 (0.238) | 20.536 (0.320) | -43.741 (0.459) |
| PCET_RT | 2.501 (0.976) | **65.206 (0.028)\*** | -164.210 (0.052)<sup>+</sup> |
| CPT_RT | -2.936 (0.716) | 3.763 (0.182) | -9.535 (0.237) |
| PMAT_RT | -814.680 (0.435) | 312.405 (0.391) | -18.319 (0.986) |
| SLNB_RT | -20.857 (0.423) | 5.224 (0.566) | -15.582 (0.549) |
| GNG_RT | -5.057 (0.528) | 3.399 (0.225) | -11.660 (0.145) |
| SPVRT_RT | -573.088 (0.309) | 271.086 (0.168) | -832.333 (0.138) |
| MPRAXIS_RT | -28.765 (0.092)<sup>+</sup> | -3.168 (0.597) | 1.793 (0.917) |
| ER40_RT | **-151.255 (0.017)\*** | 8.433 (0.705) | -1.582 (0.980) |

To detect subtle effects across cognitive tests, we calculated subject-level composite z-scores by integrating performance across all tests, separately for accuracy and inverse reaction time. Overall cognitive efficiency was then calculated by combining the two composite z-scores for each subject. GAM analyses revealed a consistent positive association between plasma natural anti-NMDAR1 autoantibody levels and overall cognitive efficiency (Table 2). In the primary model (Model 2), higher autoantibody levels were significantly associated with greater overall cognitive efficiency (B = 0.174, p = 0.0062; FDR-adjusted p = 0.0186) with a small effect size (partial r: 0.075; partial R² = 0.56%). This association remained statistically significant at the nominal level in Model 3 after additional adjustment for depression, anxiety, and PTSD (B = 0.150, p = 0.0187), although it did not survive FDR correction (adjusted p = 0.0561) and the effect estimate was attenuated following additional covariate adjustment. A similar positive association was observed in Model 1 (B = 0.189, p = 0.0030; FDR-adjusted p = 0.009).

**Table 2.** GAM coefficient estimates for overall cognitive function.

| **Cognition** | **Predictor** | **Model 1** | **Model 2** | **Model 3** |
|---|---|---|---|---|
| **Overall Accuracy** | **Autoantibody** | 0.175 (p=0.084)<sup>+</sup> | 0.145 (p=0.150) | 0.113 (p=0.261) |
|  | **TBI** | -0.002 (p=0.958) | 0.001 (p=0.987) | -0.008 (p=0.822) |
|  | **Autoantibody × TBI** | 0.028 (p=0.783) | 0.024 (p=0.810) | 0.020 (p=0.841) |
|  | **Age** | edf=3.57 (**p<0.0001**)<sup>\*\*\*</sup> | edf=3.15 (**p=0.0094**)**\*\*** | edf=3.20 (**p=0.0085**)**\*\*** |
|  | **Education** | — | 0.082 (**p<0.0001**)**\*\*\*** | 0.080 (**p<0.0001**)**\*\*\*** |
|  | **Depression** | — | — | -0.001 (p=0.663) |
|  | **Anxiety** | — | — | edf=2.64 (**p=0.045**)**\*** |
|  | **PTSD** | — | — | -0.004 (**p=0.0038**)**\*\*** |
| **Overall Inverse Reaction Time** | **Autoantibody** | 0.207 (p=0.054)<sup>+</sup> | 0.203 (p=0.059)<sup>+</sup> | 0.181 (p=0.094)<sup>+</sup> |
|  | **TBI** | -0.073 (p=0.052)<sup>+</sup> | -0.073 (p=0.052)<sup>+</sup> | -0.062 (p=0.104) |
|  | **Autoantibody × TBI** | 0.164 (p=0.128) | 0.164 (p=0.128) | 0.149 (p=0.170) |
|  | **Age** | edf=4.61 (**p=0.0002**)**\*\*\*** | edf=4.75 (**p=0.0004**) | -0.019 (**p=0.0012**) |
|  | **Education** | — | 0.011 (p=0.592) | edf=6.92 (p=0.053)<sup>+</sup> |
|  | **Depression** | — | — | -0.009 (**p=0.014**)**\*** |
|  | **Anxiety** | — | — | edf=4.32 (p=0.109) |
|  | **PTSD** | — | — | 0.003 (**p=0.044**)**\*** |
| **Overall Efficiency** | **Autoantibody** | 0.189 (**p=0.0030**)**\*\*** | 0.174 (**p=0.0062**)**\*\*** | 0.150 (**p=0.0187**)**\*** |
|  | **TBI** | -0.038 (p=0.092)<sup>+</sup> | -0.036 (p=0.103) | -0.036 (p=0.104) |
|  | **Autoantibody × TBI** | 0.097 (p=0.130) | 0.095 (p=0.136) | 0.089 (p=0.163) |
|  | **Age** | edf=2.54 (**p=0.0189**)**\*** | edf=5.79 (**p=0.0067**)**\*\*** | edf=5.70 (**p=0.0063**)**\*\*** |
|  | **Education** | — | 0.047 (**p<0.0001**)**\*\*\*** | 0.046 (**p=0.0002**)**\*\*\*** |
|  | **Depression** | — | — | -0.005 (**p=0.015**)**\*** |
|  | **Anxiety** | — | — | edf=5.49 (p=0.067)<sup>+</sup> |
|  | **PTSD** | — | — | -0.001 (p=0.477) |

When examined separately, overall accuracy showed a positive but nonsignificant association with autoantibody levels in all three models (Model 2, Figure 1A), with a trend toward significance in Model 1 (B = 0.175, p = 0.084). Overall inverse reaction time also showed consistently positive associations, with trends toward significance in all three models (Model 2: B = 0.203, p = 0.059; Figure 1B). Together, these patterns contributed to the significant positive association observed for overall cognitive efficiency (Model 2, Figure 1C). Neither the main effect of TBI history nor its interaction with autoantibody levels was significant for any of the three cognitive composite measures, indicating no evidence that the observed associations differed according to TBI history. Age was significantly associated with cognitive performance in most models, often with nonlinear patterns. Education was positively associated with overall accuracy and cognitive efficiency. Associations with psychiatric variables in Model 3 varied across cognitive measures. As a complementary approach, autoantibody levels were converted into a categorical factor (H: top 25%; L: bottom 75%). Subjects in the high-autoantibody group demonstrated significantly greater overall cognitive efficiency (p = 0.003; FDR-adjusted p = 0.009) and inverse reaction time (p = 0.028; FDR-adjusted p = 0.042) than those in the low-autoantibody group, whereas overall accuracy did not differ significantly between groups (p = 0.163) (Figure 1D-F). These associations were similar in subjects with and without TBI history. Raw data points for these analyses are presented in Supplemental Figure 3.

**Figure 1.**
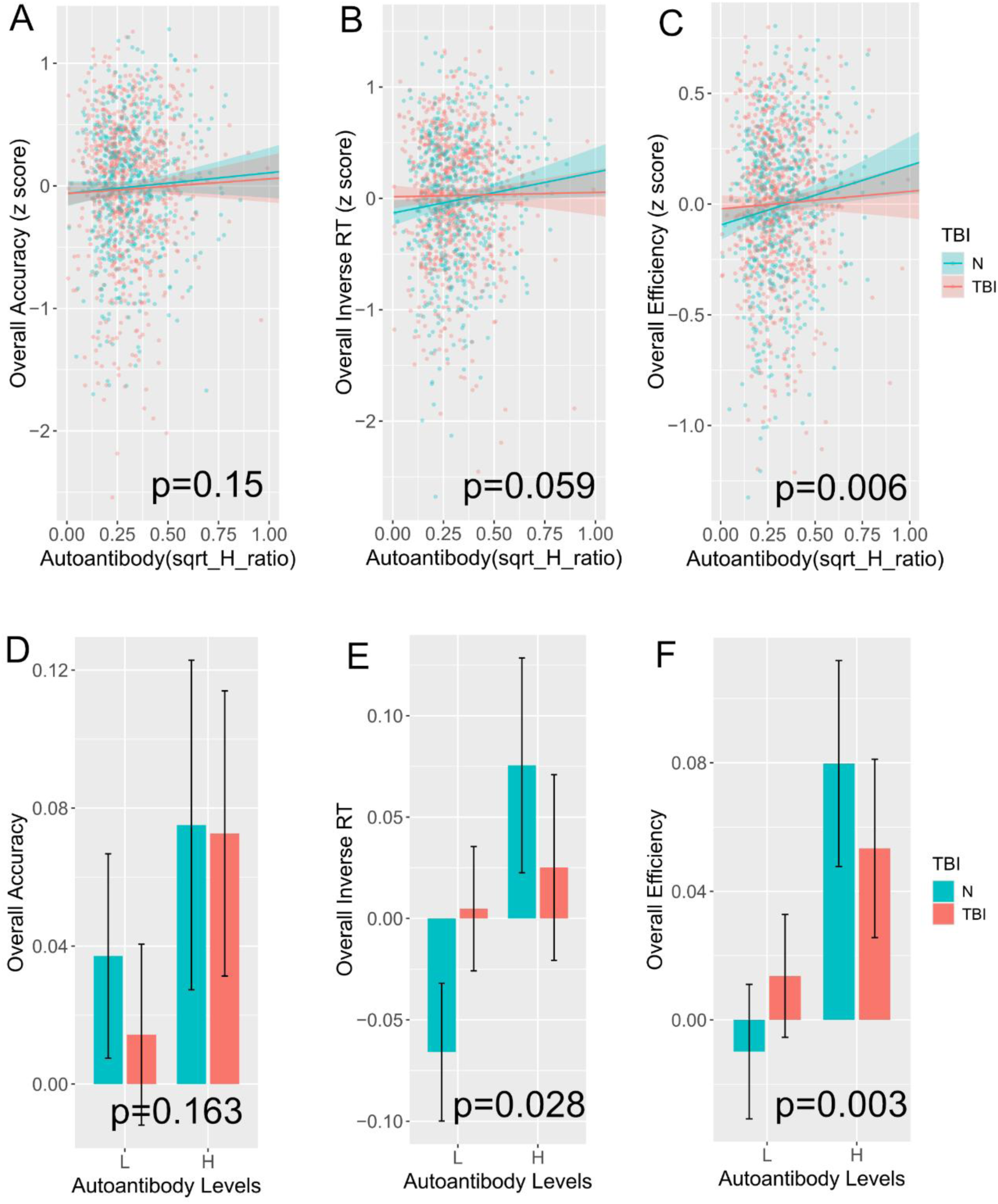
Beneficial association of natural anti-NMDAR1 autoantibodies with cognitive efficiency in healthy humans. Model 2 generalized additive models (GAMs) were used to examine the effects of autoantibody levels, TBI history, and their interaction on cognitive performance, adjusting for age and education. Autoantibody levels were square-root transformed to improve residual normality. No significant effects of TBI history or autoantibody × TBI history interactions were observed. Autoantibody levels were modeled as a continuous variable (**A-C**) or as a categorical variable (**D-F**; H, top 25%; L, bottom 75%). Panels A and D show overall accuracy, panels B and E show inverse reaction time, and panels C and F show overall cognitive efficiency. Continuous modeling (**A**) showed a non-significant association between autoantibody levels and overall accuracy (B = 0.145, p = 0.15), consistent with the categorical analysis (**D**; B = 0.048, p = 0.163). Both models explained 3.84% of the variance in accuracy (adjusted R² = 0.0332). Continuous modeling (**B**) showed a trend toward a positive association between autoantibody levels and inverse reaction time (B = 0.203, p = 0.0587), while the categorical analysis (**E**) demonstrated significantly higher performance in the high-autoantibody group (B = 0.081, p = 0.0282). The models explained 2.69% and 2.78% of the variance, respectively (adjusted R² = 0.0205 and 0.0213). Continuous modeling (**C**) revealed a significant positive association between autoantibody levels and overall cognitive efficiency (B = 0.174, p = 0.0062), which was also observed in the categorical analysis (**F**; B = 0.065, p = 0.003). The models explained 3.34% and 3.36% of the variance, respectively (adjusted R² = 0.0263 and 0.0264). Shaded regions indicate 95% confidence intervals for continuous models; error bars indicate standard errors for categorical models. AAB, autoantibody; H, high level; L, low level; TBI, pre-deployment TBI; N, non TBI.

### Human hearing preservation association

Hearing loss was analyzed as a binary outcome (normal hearing vs. hearing loss) using logistic regression models. In approximately 1,340 Marines, 19.43% exhibited hearing loss in at least one ear at one or more tested frequencies (500, 1000, 3000, or 6000 Hz; Table 3). Hearing loss was most prevalent at 6000 Hz (15.51%), followed by 3000 Hz (5.12%), 500 Hz (4.21%), and 1000 Hz (0.90%). Higher plasma natural anti-NMDAR1 autoantibody levels were consistently associated with a greater probability of normal hearing across all tested frequencies (Table 3; Figure 2A-E). The association reached statistical significance at 3000 Hz (p = 0.0034; FDR-adjusted p = 0.017) and showed trend-level associations at 1000 Hz (p = 0.058; FDR-adjusted p = 0.094) and 6000 Hz (p = 0.075; FDR-adjusted p = 0.094). When hearing loss was defined as impairment at one or more tested frequencies, higher autoantibody levels were significantly associated with increased odds of being free of hearing loss (B = 1.016, OR = 2.76, 95% CI 1.01–7.54, p = 0.047), although this association did not survive FDR correction (adjusted p = 0.094; Figure 2E), suggesting a protective association with hearing outcomes. Neither TBI history nor the autoantibody × TBI history interaction showed a significant association with hearing performance.

**Figure 2.**
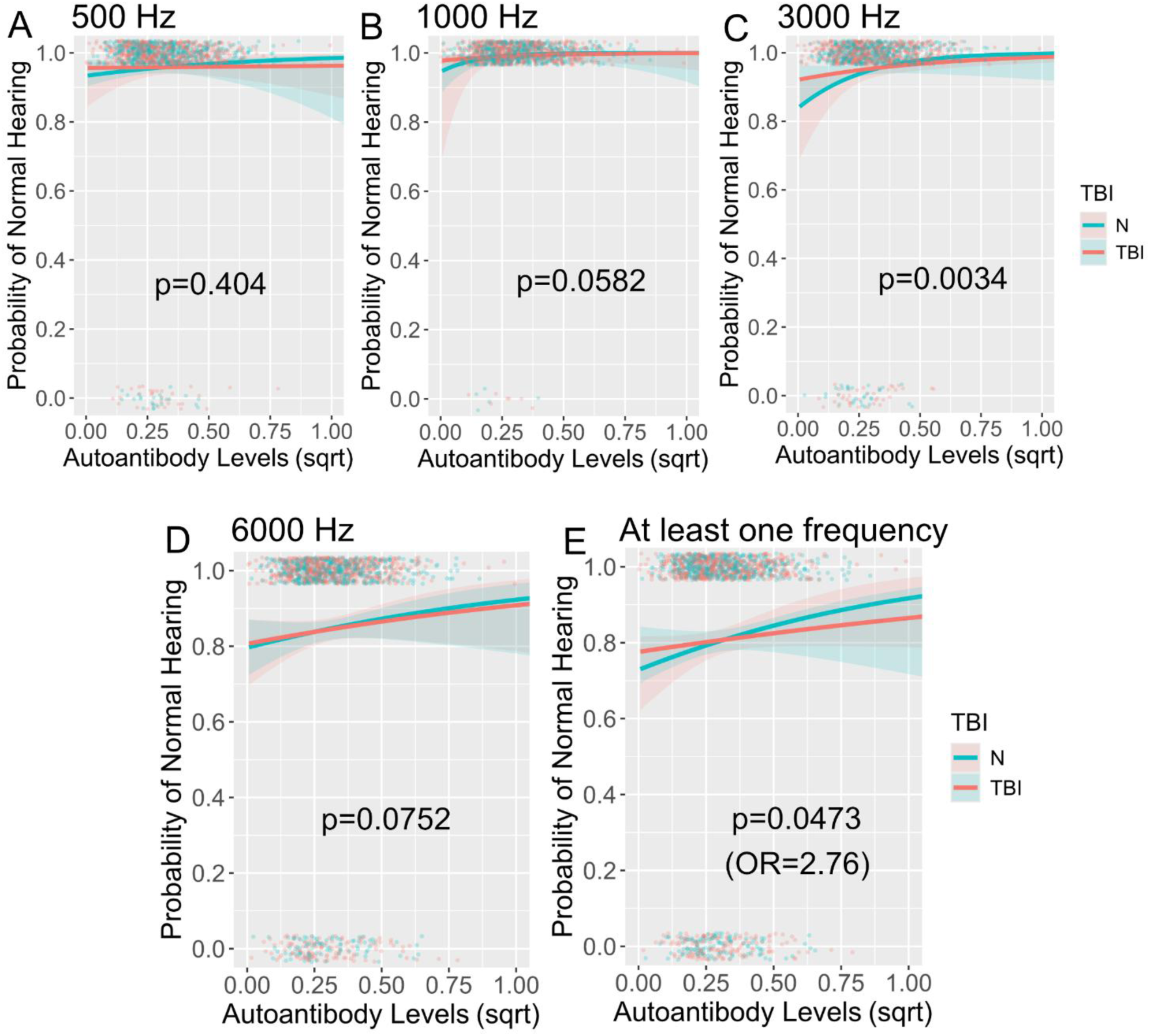
Association of natural anti-NMDAR1 autoantibody levels with a lower probability of hearing loss. Hearing thresholds were assessed at 500, 1000, 3000, and 6000 Hz in both ears. Hearing loss at each frequency was defined as impairment in either ear. Overall hearing loss was defined as impairment at one or more tested frequencies. Binary logistic regression models were used to examine the association between autoantibody levels and hearing status, with age, TBI history, and the autoantibody × TBI history interaction included in all models. No significant main effects of TBI history or autoantibody × TBI history interactions were observed. Autoantibody levels were square-root transformed prior to analysis because of their right-skewed distribution. Raw binary hearing outcomes were overlaid on the fitted logistic regression curves; shaded regions indicate 95% confidence intervals. **(A)** Hearing loss at 500 Hz (B = 0.85, p = 0.404). **(B)** Hearing loss at 1000 Hz (B = 5.21, p = 0.0582). **(C)** Hearing loss at 3000 Hz (B = 3.07, p = 0.0034). **(D)** Hearing loss at 6000 Hz (B = 0.994, p = 0.075). **(E)** Overall hearing loss, defined as impairment at one or more tested frequencies (B = 1.016, p = 0.0473). TBI, pre-deployment TBI; N, non TBI.

**Table 3.**
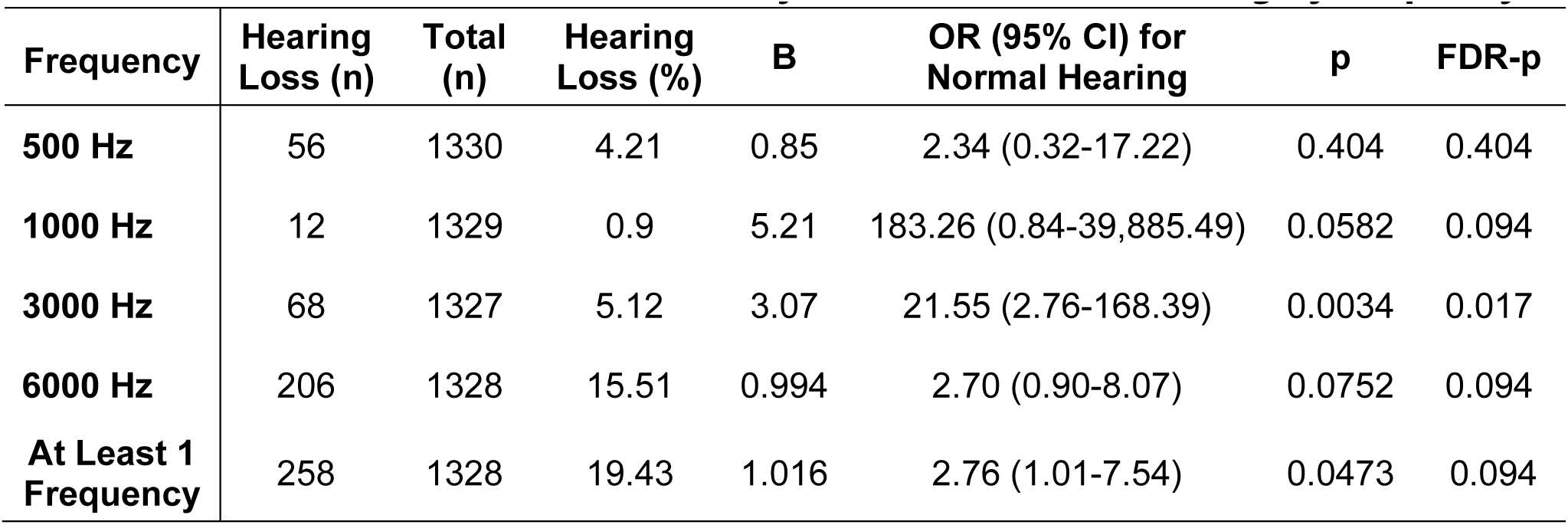
Association between autoantibody levels and normal hearing by frequency.

To examine the specificity of the beneficial associations between natural anti-NMDAR1 autoantibody levels and brain functions, we also assessed autoantibody associations with unrelated physical traits, including height, weight, and blood pressure. No significant associations were observed (Supplemental Table 3).

### Beneficial Effects of IgM Anti-NMDAR1 Autoantibodies in Mice

Human studies have suggested a significant association between higher plasma autoantibody levels and better overall cognitive function and a lower probability of hearing loss. Given that natural human autoantibodies are predominantly of the IgM isotype ^11, 12^, we further investigated whether IgM anti-NMDAR1 autoantibodies may beneficially modulate brain function in mice. We previously established a robust immunization protocol to generate anti-NMDAR1 autoantibodies against NMDAR1 P2 antigen in wildtype C57 mice ^18^. These antibodies were predominantly of the IgG isotype (Supplemental Figure 4A) and impaired both spatial working memory and recall of fear extinction, but had no effect on sensorimotor gating, based on analyses combining three independent cohorts to increase statistical power (Supplemental Figure 4B-H). Using the same immunization protocol, we immunized *Aicda* deficient mice with the NMDAR1 P2 antigen and generated exclusively IgM anti-NMDAR1 autoantibodies (Figure 3).

**Figure 3.**
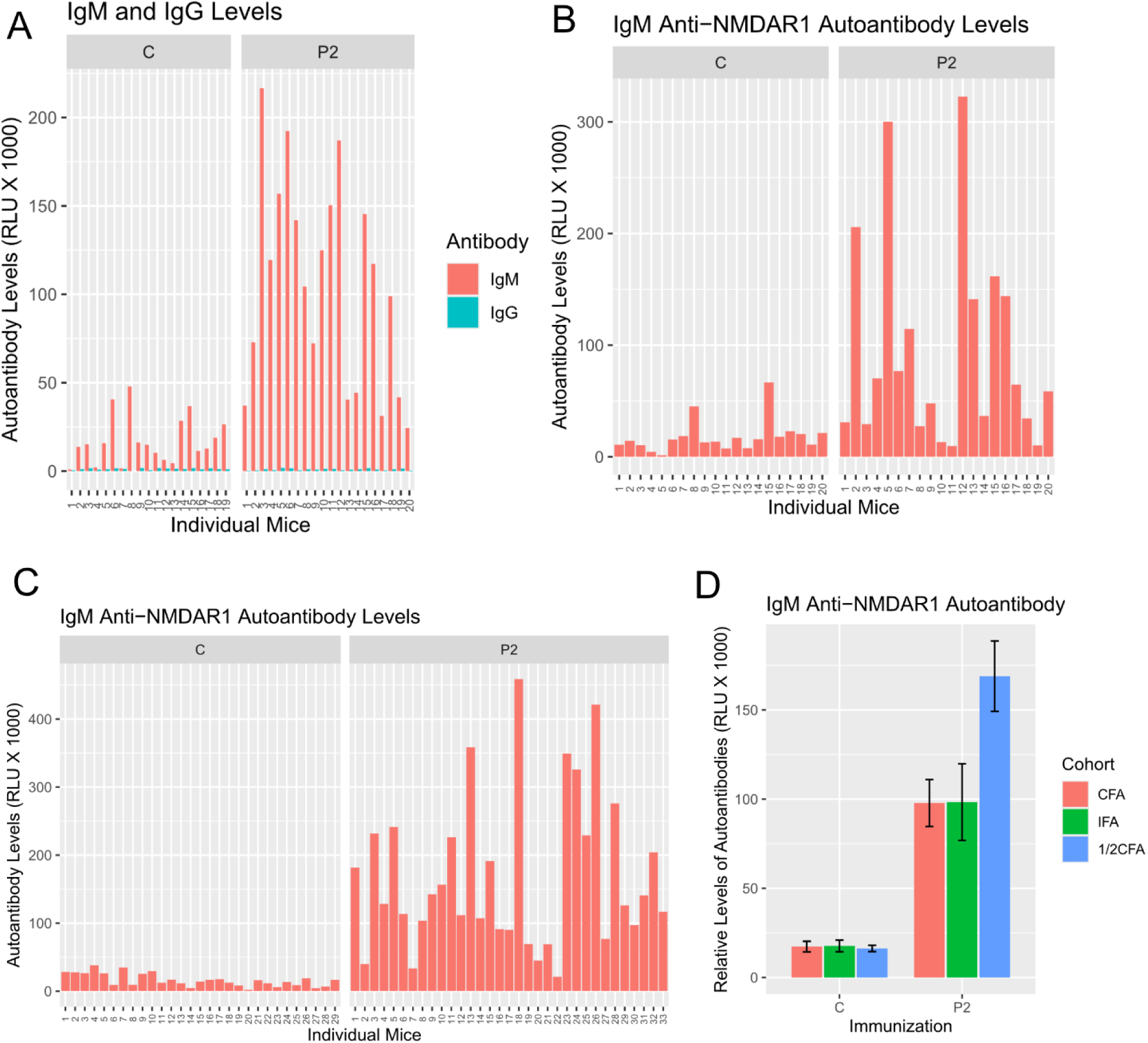
Generation of blood IgM anti-NMDAR1 autoantibodies against NMDAR1 P2 antigen in *Aicda* mutant mice. Mice were immunized with either Complete Freund’s Adjuvant (CFA) or Incomplete Freund’s Adjuvant in the absence or presence of the NMDAR1 P2 antigen. Quantification of blood anti-NMDAR1 autoantibodies were conducted one month after immunization. **(A)** Mouse cohort 1 was immunized with CFA (containing 4 mg/ml desiccated M. tuberculosis, H37Ra) with or without the P2 peptide. IgM anti-NMDAR1 autoantibodies were induced in mice immunized with CFA plus P2, whereas only baseline levels of IgM autoantibodies were detected in control mice receiving CFA alone. No IgG anti-NMDAR1 autoantibodies were detected in either group regardless of P2 immunization. **(B)** Mouse cohort 2 was immunized with Incomplete Freund’s Adjuvant with or without the P2 peptide. IgM anti-NMDAR1 autoantibodies were induced in mice immunized with P2, whereas only baseline levels of IgM autoantibodies were detected in control mice. **(C)** Mouse cohort 3 was immunized with a half dose of CFA (containing 2 mg/ml desiccated M. tuberculosis, H37Ra) with or without the P2 peptide. IgM anti-NMDAR1 autoantibodies were induced in mice immunized with CFA plus P2, whereas only baseline levels of IgM autoantibodies were detected in control mice receiving CFA alone. **(D)** A significant interaction between P2 and cohort was detected (F(2,127) = 4.40, p = 0.0142). Levels of IgM anti-NMDAR1 autoantibodies in cohort 3 were significantly higher than in either cohort 1 or cohort 2, suggesting that CFA containing 2 mg/ml desiccated M. tuberculosis H37Ra was more effective at inducing IgM responses. CFA: Complete Freund’s Adjuvant (containing 4 mg/ml desiccated M. tuberculosis, H37Ra); IFA: Incomplete Freund’s Adjuvant, 1/2CFA: A half dose of Complete Freund’s Adjuvant (containing 2 mg/ml desiccated M. tuberculosis, H37Ra). Data were presented as Mean+SEM.

Three independent cohorts of *Aicda* mutant mice (Supplemental Table 4) were used to evaluate the efficiency of IgM anti-NMDAR1 autoantibody induction using the NMDAR1 P2 antigen. IgM anti-NMDAR1 autoantibodies were successfully generated with all three P2 antigen formulations. As expected, no IgG anti-NMDAR1 autoantibodies were detected in *Aicda* mutant mice (Figure 3A), regardless of whether they were immunized with or without the P2 antigen. Production of IgM anit-NMDAR1 autoantibodies was significantly more efficient in cohort 3 (Figure 3C-D) with the CFA formulation contained only 50% of the standard amount of Mycobacterium tuberculosis H37Ra.

We performed the same behavioral tests in our current *Aicda* mouse model as those previously conducted in our published wildtype C57 mouse study ^18^, allowing us to compare the behavioral findings associated with IgM and IgG anti-NMDAR1 P2 autoantibodies. These tests included the T-maze, prepulse inhibition of acoustic startle (PPI), and fear conditioning. Unlike wildtype C57 mice, control *Aicda* mice performed at chance level (∼50% spontaneous alternation) in the T-maze, indicating that this test was unsuitable for assessing spatial working memory in this strain. Whether the *Aicda* mutation contributes to this limitation remains unknown. We next examined acoustic startle in PPI. Startle amplitude and habituation did not differ between P2-immunized and control-immunized *Aicda* mice in cohorts 1 and 2 (Supplemental Figures 5A–B). In cohort 3, however, control-immunized mice exhibited significantly higher startle responses than P2-immunized mice (Supplemental Figure 5C). Notably, startle responses in P2-immunized mice in cohort 3 were comparable to those in P2-immunized mice in cohorts 1 and 2. Thus, the cohort 3 difference appeared to reflect an elevated startle response in the control group rather than a reduction in startle responses in P2-immunized mice. The reason for this cohort-specific difference remains unclear. PPI enhancement was not significant in cohort 1 (p = 0.232; Supplemental Figure 5D), a trend toward significance in cohort 2 (p=0.084; Supplemental Figure 5E), and significant in cohort 3 (p = 0.0295; Supplemental Figure 5F). When the first two cohorts were combined, a significant increase in PPI was observed in mice immunized with the P2 antigen compared with control mice (F(1,74) = 4.932, p = 0.029). As no significant cohort interaction was observed, data from all three cohorts were pooled for analysis (n = 140). P2-immunized mice showed significantly greater PPI than control mice (F(1,128) = 9.527, p = 0.0025; Figure 4A). *Post hoc* analysis revealed significantly increased PPI in P2-immunized mice across all three prepulse intensities.

**Figure 4.**
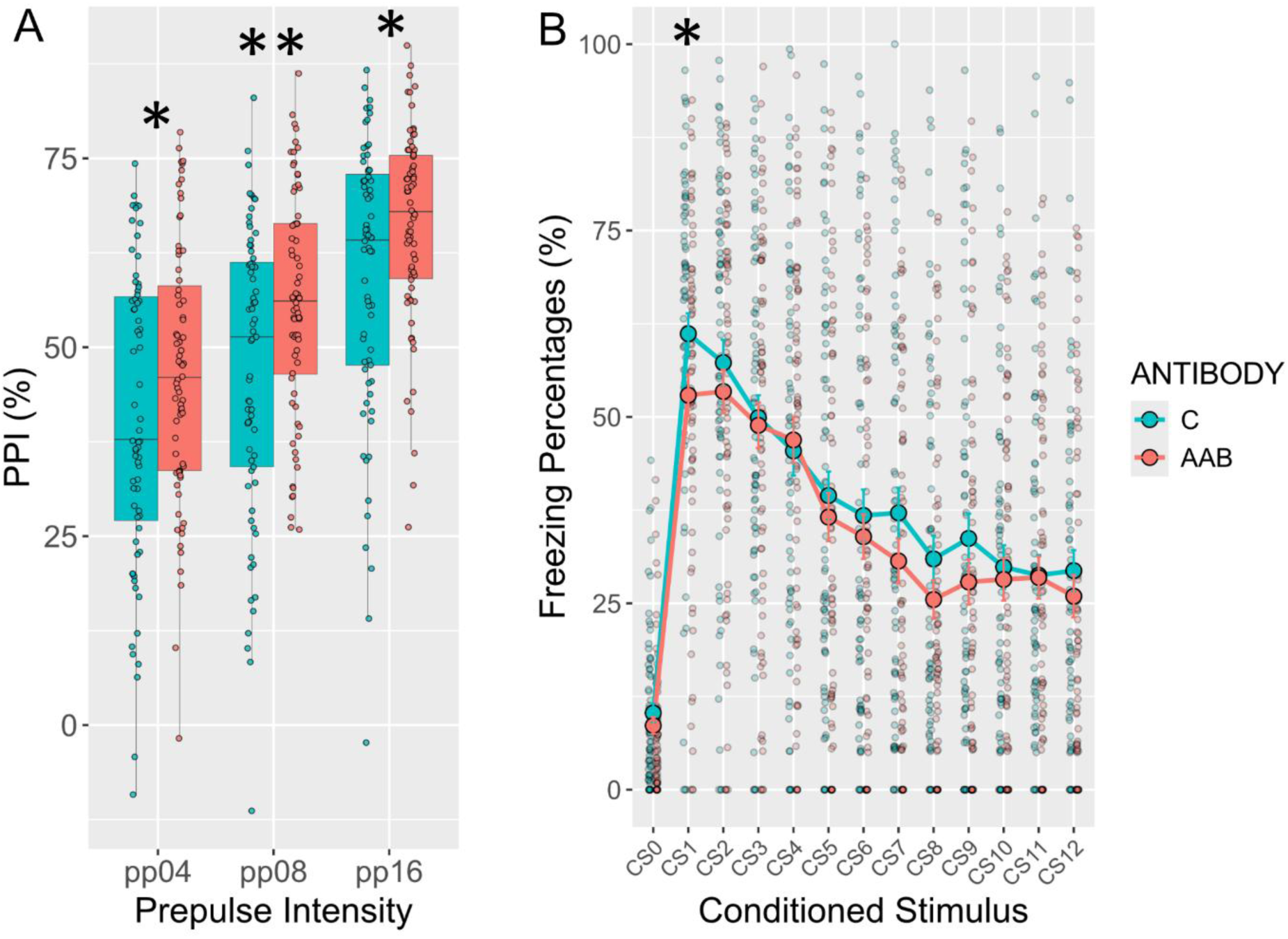
Enhancement of prepulse inhibition and fear extinction recall in *Aicda* mutant mice carrying IgM anti-NMDAR1 P2 autoantibodies. All 3 cohorts of mice were combined for analysis (n=140). (A) Mice immunized with the P2 antigen showed a significant increase in PPI compared with controls (F(1,128) = 9.527, p = 0.0025). *Post hoc* analyses revealed that PPI was significantly elevated in P2-immunized mice across all three prepulse intensities. Startle, startle habituation, and PPI of each cohort can be found in Supplemental Figure 5. Fear conditioning was also conducted for fear acquisition, contextual memory, fear extinction from Day 1 to 3 (Supplemental Figure 6). **(B)** On Day 4, fear extinction recall was assessed. Freezing percentages from CS1 were used to quantify fear extinction recall. P2-immunized mice showed significantly better fear extinction recall than control mice (F(1,137) = 5.09, p = 0.0256). CS0: pre-tone. C: Control mice; AAB: IgM anti-NMDAR1 autoantibody. Data were presented as Mean+SEM. p value: ** < 0.01; * < 0.05; ^#^ < 0.1.

Mice were further tested using fear conditioning to assess fear learning, memory, and extinction. Freezing percentages exhibited substantial variability among individual mice in our previous study in C57 mice (Supplemental Figures 4D–H). Autoantibody subtle effect on fear extinction recall became detectable when data from multiple cohorts were combined into a larger sample (Supplemental Figure 4H). Since substantial individual variability was also observed in fear conditioning in *Aicda* mice, data from all three cohorts were combined (n = 140) for analysis. No differences were observed between the two groups in fear acquisition during the tone (CS; Supplemental Figure 6A) or during the post-shock period (Supplemental Figure 6B), and contextual memory (Supplemental Figure 6C). A significant fear extinction across CS sessions was observed (F(31, 4185) = 60.696, p < 2 × 10⁻¹⁶; Supplemental Figure 6D). Autoantibody X CS interaction was not significant (F(31, 4185) = 1.238, p = 0.17). No cued memory difference was observed between the two groups, when freezing percentages from CS1 were used to quantify cued memory. In fear extinction recall, a significant fear extinction across CS sessions was observed (F(11, 1485) = 60.99, p < 2 × 10⁻¹⁶; Figure 4B). No significant interaction was observed between autoantibody and CS sessions. Freezing percentages from CS1 were used to quantify fear extinction recall (Figure 4B). A significant better fear extinction recall was observed in the P2-immunized mice than control mice (F(1, 137) = 5.09, p=0.0256).

## Discussion

An important implication of this study concerns the potential physiological and therapeutic significance of naturally occurring anti-NMDAR1 autoantibodies. Our previous studies have suggested that these autoantibodies may confer neuroprotection in the context of brain injury and neurological disorders^5, 6^. However, an essential consideration for their therapeutic development is whether they might adversely affect normal brain function. The present findings provide an encouraging perspective: in a large cohort of healthy young adults, higher circulating natural anti-NMDAR1 autoantibody levels were associated with better overall cognitive efficiency and a lower likelihood of hearing loss, with associations across individual cognitive measures generally favoring better performance. Although the observed associations were modest, their broad distribution across multiple aspects of brain function suggests that naturally occurring anti-NMDAR1 autoantibodies are not necessarily detrimental under physiological conditions and may instead be associated with favorable brain function. These findings provide an important human translational foundation for further investigating this endogenous antibody system as a potential neuroprotective therapeutic approach.

The effects of naturally occurring anti-NMDAR1 autoantibodies on brain function appear to be subtle and broadly distributed across cognitive domains in humans. Modeling such effects in mice is therefore challenging and may require large sample sizes to detect reliable behavioral differences, particularly for outcomes such as fear-extinction recall where the observed improvement was modest. Nevertheless, our mouse experiments provide complementary evidence that these autoantibodies can influence neurobehavioral function, including sensorimotor gating and fear extinction recall. Together, these human and experimental findings extend the potential beneficial associations and behavioral effects of natural anti-NMDAR1 autoantibodies to both healthy humans and experimental animals.

These findings also complement previous observations that naturally occurring anti-NMDAR1 autoantibodies are associated with slower cognitive decline in patients with Alzheimer’s disease^5^, protection against TBI-associated depression and PTSD symptoms^6^, and reduced severity of negative symptoms and improved social functioning in individuals with schizophrenia, as reported by other investigators^7, 8^. The convergence of findings across healthy individuals, neurological and psychiatric populations, and experimental animal models raises the possibility that naturally occurring anti-NMDAR1 autoantibodies contribute to resilience across multiple domains of brain function.

The associations between autoantibody levels and cognitive performance in the present healthy cohort were modest but directionally consistent across overall cognitive efficiency, accuracy, and reaction time. Overall cognitive efficiency showed the strongest association (partial r = 0.075), corresponding to approximately 0.56% of unique variance explained after adjustment for age and education. Although modest, this effect size is notable for a single peripheral biological predictor of a complex phenotype and exceeds the variance typically explained by individual common genetic variants (single SNPs), which generally have very small effects on complex traits ^23, 24^. The magnitude of these associations may also have been underestimated by the characteristics of the cognitive assessment. The UPenn Computerized Neurocognitive Battery (CNB) was originally developed primarily to characterize cognitive deficits across psychiatric and neurological populations, rather than to sensitively detect subtle individual differences among high-functioning, cognitively healthy individuals. In healthy young adults, ceiling effects and restricted score distributions in some CNB measures may limit statistical sensitivity and attenuate associations with biological predictors.

Thus, the relatively small effect sizes should be interpreted in the context of the healthy population and the sensitivity of the assessment instrument, rather than as evidence of limited biological relevance. Importantly, the associations were not restricted to an individual cognitive task but were observed across multiple tasks and cognitive domains, suggesting that autoantibody levels may relate to a broader aspect of cognitive functioning rather than a narrowly defined ability.

In addition to cognitive performance, we found that higher natural anti-NMDAR1 autoantibody levels were associated with a lower likelihood of hearing loss. In the MRS-II, most hearing loss occurs between 3 to 6 kHz, characteristic of noise-induced hearing loss and closely linked to glutamate excitotoxicity. Excessive noise triggers excessive glutamate release at inner hair cell synapses, leading to excitotoxic damage of auditory nerve fibers, a process partially mediated by NMDA receptors^25^. Natural anti-NMDAR1 autoantibodies may ameliorate such damage. This observation broadens the potential functional relevance of these autoantibodies beyond conventional cognitive measures.

The beneficial effects of natural anti-NMDAR1 autoantibodies were observed across many cognitive tasks rather than a single specific task. Therefore, no single cognitive task was selected for direct validation in mice. Instead, we used sensorimotor gating as a broad neurobehavioral measure linking mouse models with human cognitive outcomes. Enhanced sensorimotor gating reflects more efficient information processing and sensory filtering, a process that supports higher-order cognitive functions.

Consistent with clinical and preclinical studies, improved sensorimotor gating is associated with better cognitive organization and reduced vulnerability to cognitive disruption ^26-28^. Because natural human autoantibodies are predominantly of the IgM isotype ^11, 12^, we generated IgM anti-NMDAR1 autoantibodies in mice and found that these IgM autoantibodies improved sensorimotor gating and fear extinction recall. These findings provide experimental support for a potential causal role of natural anti-NMDAR1 autoantibodies in promoting cognitive function, extending beyond the associations observed in human studies.

A key question raised by these findings is how circulating IgM autoantibodies can influence brain function despite an intact blood-brain barrier (BBB). About 0.1% of blood antibodies nonspecifically enter the brain in healthy rodents and humans regardless of antibody specificities or IgG or IgM isotypes ^29-31^. This low-level entry likely occurs through blood brain barrier-bypassing extracellular routes and/or adsorptive-mediated transcytosis across the blood brain barriers ^32, 33^. Whether such low-level penetration is sufficient to influence brain function has been debated. In our previous studies of immunized wildtype C57 BL/6 mice, we found that blood IgG anti-NMDAR1 autoantibodies significantly impair mouse spatial working memory with intact blood-brain barriers^18^. Our current studies suggested that blood IgM anti-NMDAR1 autoantibodies significantly improve mouse sensorimotor gating and fear extinction recall with intact blood-brain barriers. These studies suggested that chronic infiltration of blood IgG or IgM anti-NMDAR1 autoantibodies may be sufficient to impact brain function. Consistent with our findings, injection of IgM anti-amyloid β antibodies ^30^ or human natural IgM ^34^ that binds to gangliosides into mouse blood reversed mouse phenotypes of Alzheimer’s disease and amyotrophic lateral sclerosis, supporting that blood IgM antibodies can enter mouse brain to exert their functions. Such low-level brain entry may contribute to the small effect sizes observed for beneficial function of IgM anti-NMDAR1 autoantibodies on sensorimotor gating and fear extinction recall in our mouse study. Direct quantification of brain antibody levels and their localization will be important for determining how peripheral IgM antibodies influence neuronal function.

Our previous studies found that IgG anti-NMDAR1 P2 autoantibodies impairs mouse spatial working memory^18^, but our current study suggests that IgM anti-NMDAR1 P2 autoantibodies are beneficial to brain function. How can IgG and IgM anti-NMDAR1 autoantibodies targeting the same P2 epitope produce opposing functional outcomes in mice? We proposed a hypothesis to reconcile the divergent effects of IgG versus IgM anti-NMDAR1 autoantibodies on glutamate neurotransmission and excitotoxicity^10^.

Specifically, we suggest that IgM antibodies, due to their larger molecular size, are unable to access the synaptic cleft and instead selectively suppress extrasynaptic NMDAR-mediated excitotoxic signaling, thereby contributing to their beneficial and neuroprotective effects. In contrast, IgG antibodies are small and can access the synaptic cleft, where they may suppress synaptic NMDAR function and impair neurotransmission critical for cognitive processes. Future studies should quantify IgG and IgM anti-NMDAR1 autoantibodies separately in human cohorts to determine their distinct relationships with cognitive performance and neuroprotective outcomes.

Several limitations should be considered when interpreting our findings. First, the human analyses are observational and therefore cannot establish a causal relationship between natural anti-NMDAR1 autoantibodies and cognitive or auditory function.

Although the mouse experiments provide complementary experimental evidence for beneficial behavioral effects of IgM anti-NMDAR1 autoantibodies, the specific mechanisms underlying these effects remain unresolved.

## Data Availability

All data produced in the present study are available upon reasonable request to the authors

## References

1. Wu QJ, Tymianski M. Targeting NMDA receptors in stroke: new hope in neuroprotection. Molecular brain 2018; 11(1): 15.

2. Karpova A, Mikhaylova M, Bera S, Bar J, Reddy PP, Behnisch T et al. Encoding and transducing the synaptic or extrasynaptic origin of NMDA receptor signals to the nucleus. Cell 2013; 152(5): 1119–1133.

3. Dalmau J. NMDA receptor encephalitis and other antibody-mediated disorders of the synapse: The 2016 Cotzias Lecture. Neurology 2016; 87(23): 2471–2482.

4. Vaughn M, Powell S, Risbrough V, Zhou X. A novel simple immunoassay for quantification of blood anti-NMDAR1 autoantibodies. PeerJ 2025; 13: e19212.

5. Zhou X. Natural Anti-NMDAR1 autoantibodies associate with slowed decline of cognitive functions in Alzheimer’s diseases. Translational psychiatry 2026; 16(1).

6. Vaughn MN, Acheson DT, Powell SB, DeWit JM, Yurgil KA, Nievergelt CM et al. Natural anti-NMDAR1 autoantibodies are associated with lower risk for depression and PTSD symptoms after traumatic brain injury. Mol Psychiatry 2026.

7. Luykx JJ, Visscher R, Winter-van Rossum I, Waters P, de Witte LD, Fleischhacker WW et al. Clinical symptoms and psychosocial functioning in patients with schizophrenia spectrum disorders testing seropositive for anti-NMDAR antibodies: a case-control comparison with patients testing negative. Lancet Psychiatry 2024; 11(10): 828–838.

8. Hansen N, Luedecke D, Maier HB, Neyazi A, Fitzner D, Wiltfang J et al. NMDAR1 autoantibodies as potential biomarkers for schizophrenia phenotyping. Lancet Psychiatry 2024; 11(10): 780–781.

9. Zhou X. Cognitive Impact by Blood Circulating Anti-NMDAR1 Autoantibodies. J Psychiatr Brain Sci 2021; 6.

10. Zhou X. Preventive and Therapeutic Autoantibodies Protect against Neuronal Excitotoxicity. J Psychiatr Brain Sci 2023; 8(3).

11. Elkon K, Casali P. Nature and functions of autoantibodies. Nat Clin Pract Rheumatol 2008; 4(9): 491–498.

12. Lobo PI. Role of Natural Autoantibodies and Natural IgM Anti-Leucocyte Autoantibodies in Health and Disease. Front Immunol 2016; 7: 198.

13. Nilaratanakul V, Chen J, Tran O, Baxter VK, Troisi EM, Yeh JX et al. Germ Line IgM Is Sufficient, but Not Required, for Antibody-Mediated Alphavirus Clearance from the Central Nervous System. J Virol 2018; 92(7).

14. 14. DeWit JM, Tebyanian T, Unapanta A, Vaughn MN, Powell SB, Risbrough VB et al. Pro-Cognitive Effects of IgM Isotype Anti-NMDAR1 Autoantibodies in Mice. bioRxiv 2026.

15. Acheson DT, Geyer MA, Baker DG, Nievergelt CM, Yurgil K, Risbrough VB et al. Conditioned fear and extinction learning performance and its association with psychiatric symptoms in active duty Marines. Psychoneuroendocrinology 2015; 51: 495–505.

16. Baker DG, Nash WP, Litz BT, Geyer MA, Risbrough VB, Nievergelt CM et al. Predictors of risk and resilience for posttraumatic stress disorder among ground combat Marines: methods of the Marine Resiliency Study. Prev Chronic Dis 2012; 9: E97.

17. Group DaVBICW. Acute Management of Mild Traumatic Brain Injury in Military Operational Settings: Clinical Practice Guidelines and Recommendations: Defense and Veterans Brain Injury Center; 2006 December 22, 2006.

18. Yue W, Caldwell S, Risbrough V, Powell S, Zhou X. Chronic presence of blood circulating anti-NMDAR1 autoantibodies impairs cognitive function in mice. PLoS ONE 2021; 16(9): e0256972.

19. Ji B, Wang X, Pinto-Duarte A, Kim M, Caldwell S, Young JW et al. Prolonged Ketamine Effects in Sp4 Hypomorphic Mice: Mimicking Phenotypes of Schizophrenia. PLoS ONE 2013; 8(6): e66327.

20. Toth M, Gresack JE, Bangasser DA, Plona Z, Valentino RJ, Flandreau EI et al. Forebrain-specific CRF overproduction during development is sufficient to induce enduring anxiety and startle abnormalities in adult mice. Neuropsychopharmacology 2014; 39(6): 1409–1419.

21. Gresack JE, Risbrough VB, Scott CN, Coste S, Stenzel-Poore M, Geyer MA et al. Isolation rearing-induced deficits in contextual fear learning do not require CRF(2) receptors. Behav Brain Res 2010; 209(1): 80–84.

22. Anagnostaras SG, Wood SC, Shuman T, Cai DJ, Leduc AD, Zurn KR et al. Automated assessment of pavlovian conditioned freezing and shock reactivity in mice using the video freeze system. Frontiers in behavioral neuroscience 2010; 4.

23. Davies G, Lam M, Harris SE, Trampush JW, Luciano M, Hill WD et al. Study of 300,486 individuals identifies 148 independent genetic loci influencing general cognitive function. Nat Commun 2018; 9(1): 2098.

24. Savage JE, Jansen PR, Stringer S, Watanabe K, Bryois J, de Leeuw CA et al. Genome-wide association meta-analysis in 269,867 individuals identifies new genetic and functional links to intelligence. Nat Genet 2018; 50(7): 912–919.

25. Choi JE, Carpena NT, Lee JH, Chang SY, Lee MY, Jung JY et al. Round-window delivery of lithium chloride regenerates cochlear synapses damaged by noise-induced excitotoxic trauma via inhibition of the NMDA receptor in the rat. PLoS ONE 2023; 18(5): e0284626.

26. Bitsios P, Giakoumaki SG, Theou K, Frangou S. Increased prepulse inhibition of the acoustic startle response is associated with better strategy formation and execution times in healthy males. Neuropsychologia 2006; 44(12): 2494–2499.

27. Oliveras I, Rio-Alamos C, Canete T, Blazquez G, Martinez-Membrives E, Giorgi O et al. Prepulse inhibition predicts spatial working memory performance in the inbred Roman high- and low-avoidance rats and in genetically heterogeneous NIH-HS rats: relevance for studying pre-attentive and cognitive anomalies in schizophrenia. Frontiers in behavioral neuroscience 2015; 9: 213.

28. Freudenberg F, Althen H, Falk K, Bittner RA, Reif A, Plichta MM. Test-retest reliability of prepulse inhibition (PPI) and PPI correlation with working memory. Acta Neuropsychiatr 2022; 34(6): 344–353.

29. Wang Q, Delva L, Weinreb PH, Pepinsky RB, Graham D, Veizaj E et al. Monoclonal antibody exposure in rat and cynomolgus monkey cerebrospinal fluid following systemic administration. Fluids Barriers CNS 2018; 15(1): 10.

30. Banks WA, Farr SA, Morley JE, Wolf KM, Geylis V, Steinitz M. Anti-amyloid beta protein antibody passage across the blood-brain barrier in the SAMP8 mouse model of Alzheimer’s disease: an age-related selective uptake with reversal of learning impairment. Exp Neurol 2007; 206(2): 248–256.

31. Banks WA. Immunotherapy and neuroimmunology in Alzheimer’s disease: a perspective from the blood-brain barrier. Immunotherapy 2010; 2(1): 1–3.

32. Broadwell RD, Sofroniew MV. Serum proteins bypass the blood-brain fluid barriers for extracellular entry to the central nervous system. Exp Neurol 1993; 120(2): 245–263.

33. Banks WA. From blood-brain barrier to blood-brain interface: new opportunities for CNS drug delivery. Nature reviews 2016; 15(4): 275–292.

34. Xu X, Denic A, Jordan LR, Wittenberg NJ, Warrington AE, Wootla B et al. A natural human IgM that binds to gangliosides is therapeutic in murine models of amyotrophic lateral sclerosis. Dis Model Mech 2015; 8(8): 831–842.

