## Supplemental Materials for "Beneficial Effects of Natural Anti-NMDAR1 Autoantibodies with Brain Function in Healthy Humans and Mice"

### Supplemental Figure Legend

**Supplemental Figure 1. Distribution of demographic and psychiatric measures in the MRS-II cohort.** Among 1,340 male Marines, the distributions of age (**A**), years of education (**B**), depression scores (**C**), anxiety scores (**D**), and PTSD symptom scores (**E**) are shown.

**Supplemental Figure 2. Representative GAM analyses of natural anti-NMDAR1 autoantibody levels and their interaction with TBI history on accuracy and reaction time outcomes in selected Penn CNB tasks.** Model 2 generalized additive models (GAMs) were used to examine the effects of autoantibody levels, TBI history, and their interaction on cognitive performance, adjusting for age and education. Autoantibody levels were square-root transformed to improve residual normality. Raw data points were overlaid on GAM analysis. Tasks showing significant interactions with TBI history or outcomes in which the autoantibody main effect was opposite to the overall pro-cognitive pattern were plotted for detailed examination. **A-C**: CPW, PCET, and PMAT accuracy. **D-F**: PCET, CPW, and ER40 reaction time. TBI, pre-deployment TBI; N, non TBI.

**Supplemental Figure 3. GAM analyses of overall accuracy, overall inverse reaction time, and overall efficiency overlaid with raw data.** Model 2 generalized additive models (GAMs) were used to examine the effects of autoantibody levels, TBI history, and their interaction on cognitive performance, adjusting for age and education. Autoantibody levels were converted as a categorical factor (H: top 25%; L: bottom

75%). Raw data points were overlaid on GAM analyses of overall accuracy **(A)**, overall inverse reaction time **(B)**, and overall efficiency **(C)**. TBI, pre-deployment TBI; N, non TBI.

**Supplemental Figure 4. Generation of predominant IgG anti-NMDAR1 P2 autoantibodies in C57 wildtype mice by active immunization and combined analysis of T-maze, PPI, and fear conditioning. (A)** Immunization with the NMDAR1 P2 antigen induced predominantly IgG anti-NMDAR1 autoantibodies, accompanied by a smaller IgM anti-NMDAR1 autoantibody response in C57 wildtype mice. One pilot cohort and 2 independent cohorts of immunized C57 mice were analyzed and reported separately in our previous publication[18]. To detect subtle effects of the autoantibodies, we combined the 3 cohorts for analysis because of no cohort interaction. Significant reduced spontaneous alternation was observed in T-maze (**B**, $p=1.6e-11$). No differences were observed in PPI (**C**). In fear conditioning, no differences were detected in fear acquisition (**D** and **E**), contextual memory (**F**), fear extinction (**G**). (**H**) A significantly higher freezing percentage was detected in mice carrying the autoantibodies at CS1, indicating impaired fear extinction recall. C: Control; AAB: Autoantibody.

**Supplemental Figure 5. Acoustic startle response and prepulse inhibition (PPI) in each cohort of immunized *Aicda* mice.** Startle response from immunized *Aicda* mouse cohort 1 (**A**), cohort 2 (**B**), and cohort 3 (**C**). No differences in startle or startle habituation were observed in cohort 1 and 2. In cohort 3, startle amplitudes were significantly higher in immunized control mice than mice immunized with the P2 antigen ($F(1,58) = 12.328$, $p = 0.0009$). No differences in startle habituation were observed between the two groups. For PPI, no significant PPI difference in cohort 1 (**D**, $p = 0.23$). A trend toward significance in PPI was found in cohort 2 (**E**, $p = 0.08$). A significant PPI difference was observed in cohort 3 (**F**, $p = 0.0295$). *** < 0.001; ** < 0.01. C: Control; AAB: Autoantibody.

**Supplemental Figure 6. Fear conditioning experiments in immunized *Aicda* mice.** All 3 cohorts of mice were combined for analysis (n=140). On Day 1, no differences were observed between mice immunized with or without the P2 antigen in fear acquisition during the tone (**A**) or during the post-shock period (**B**). (**C**) On Day 2, contextual memory was assessed by measuring freezing behavior during the first four minutes, and no differences were observed between the two groups. (**D**) On Day 3, cued memory and fear extinction were assessed. Both groups showed robust fear extinction across trials. Freezing percentages from CS1 were used to quantify cued memory. No differences in cued memory were detected between the two groups. Data were presented as Mean+SEM. C: Control; AAB: Autoantibody.

### Supplemental Figure 1

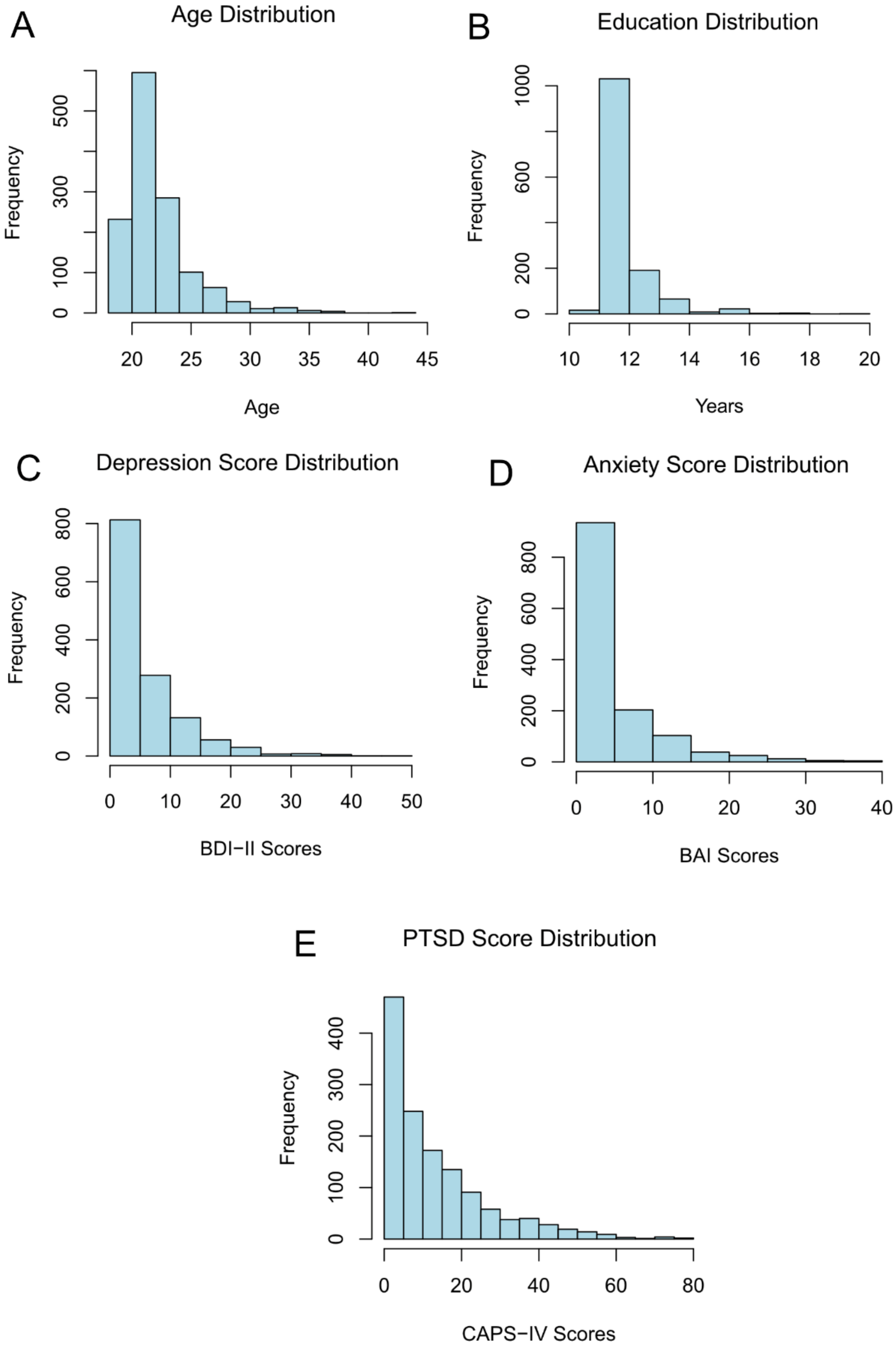

### Supplemental Figure 2

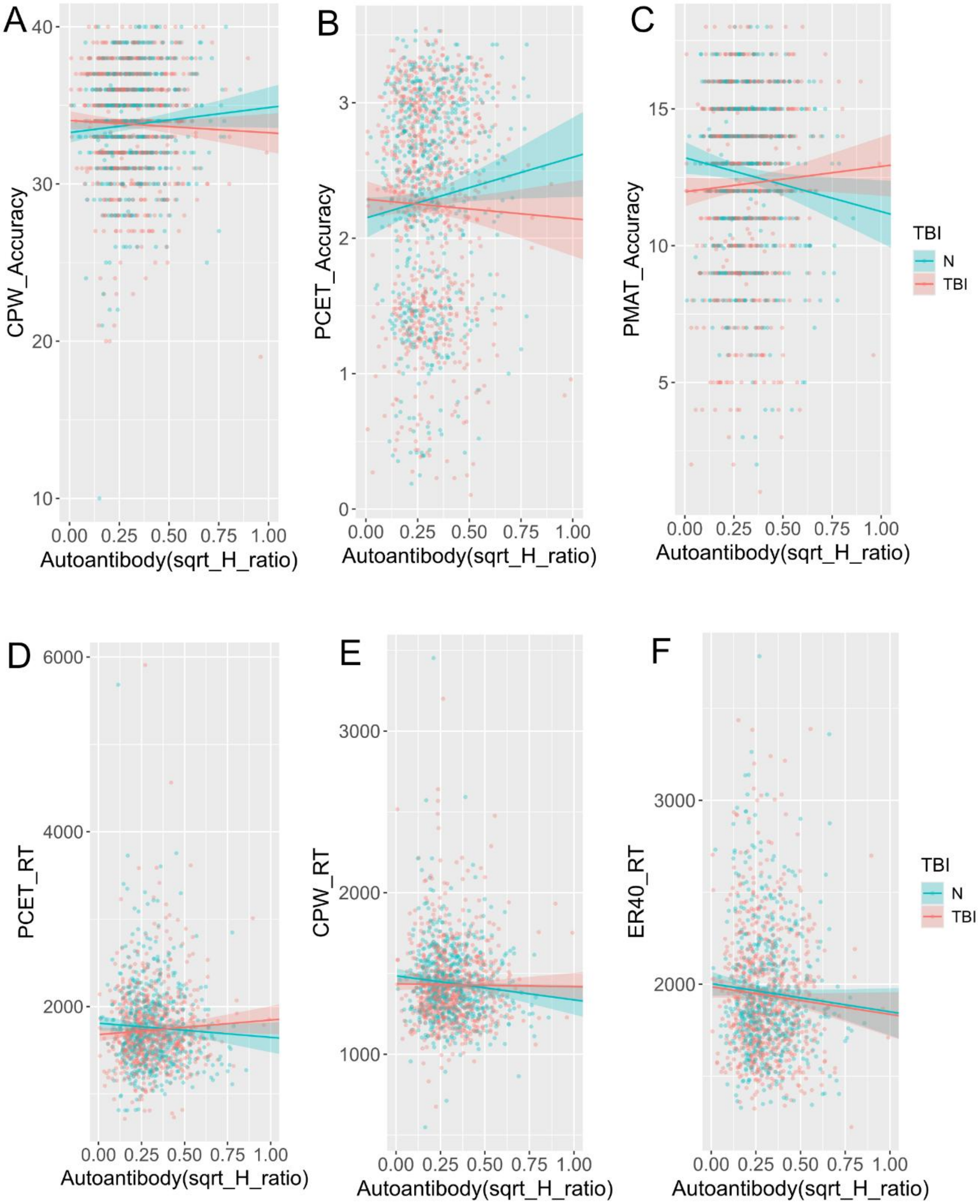

### Supplemental Figure 3

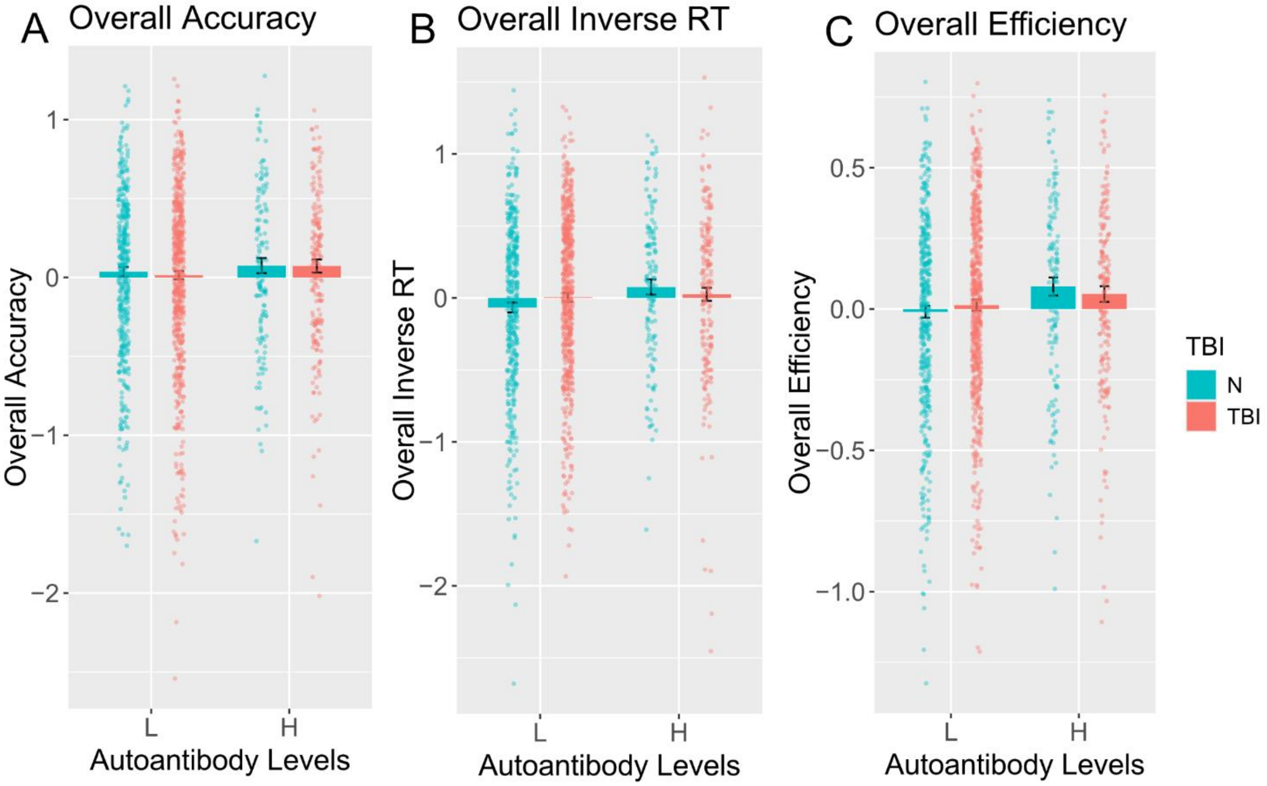

### Supplemental Figure 4

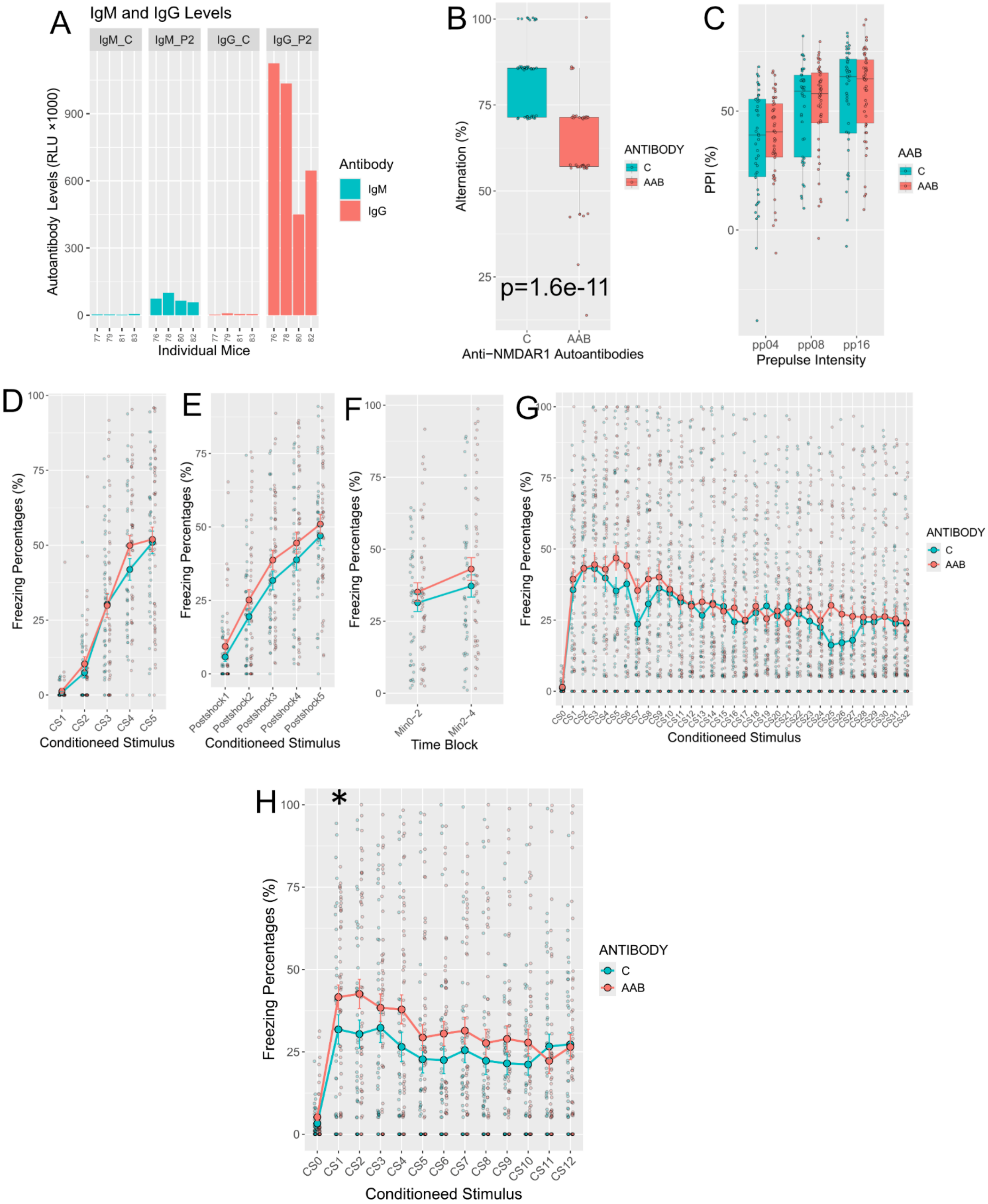

### Supplemental Figure 5

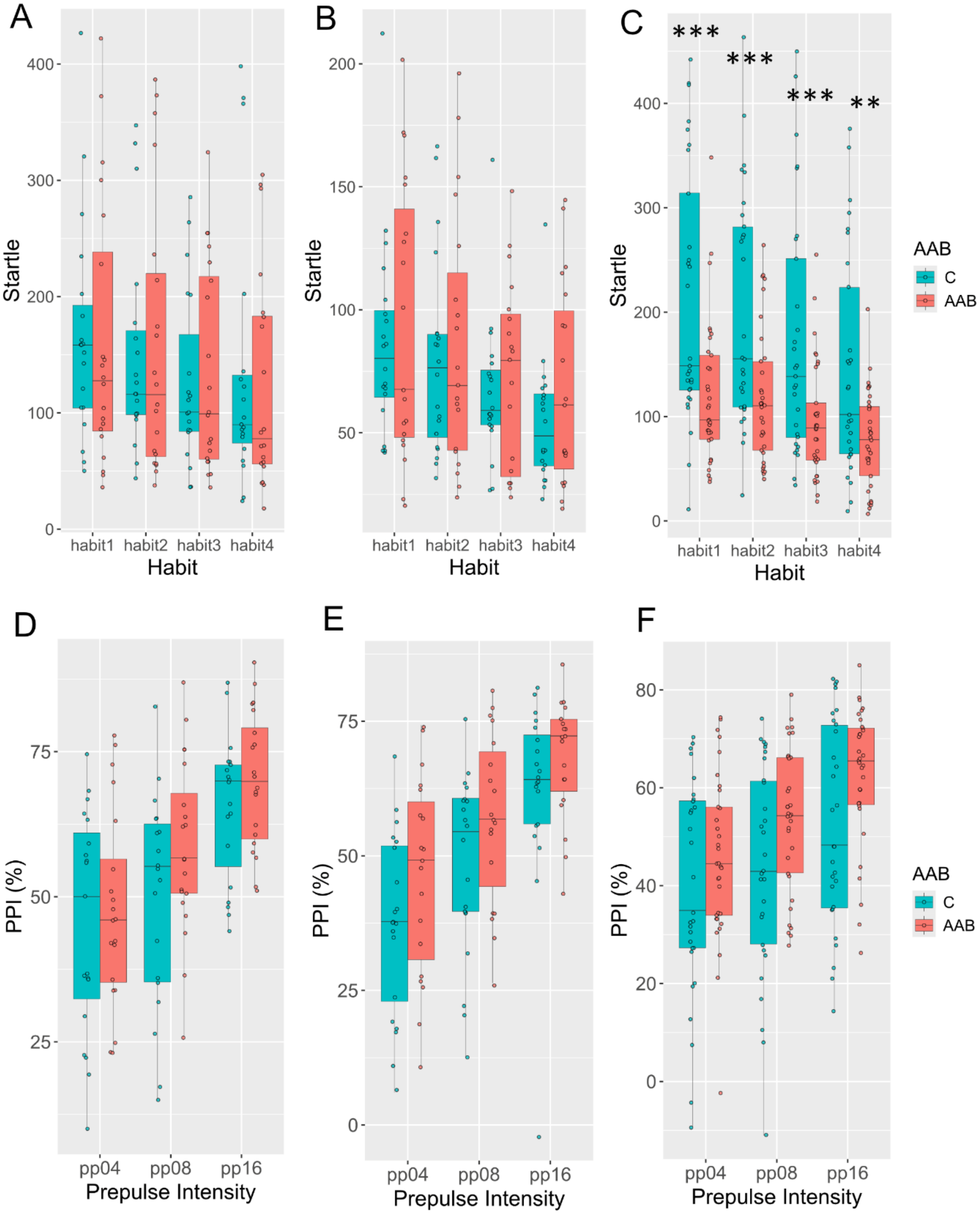

### Supplemental Figure 6

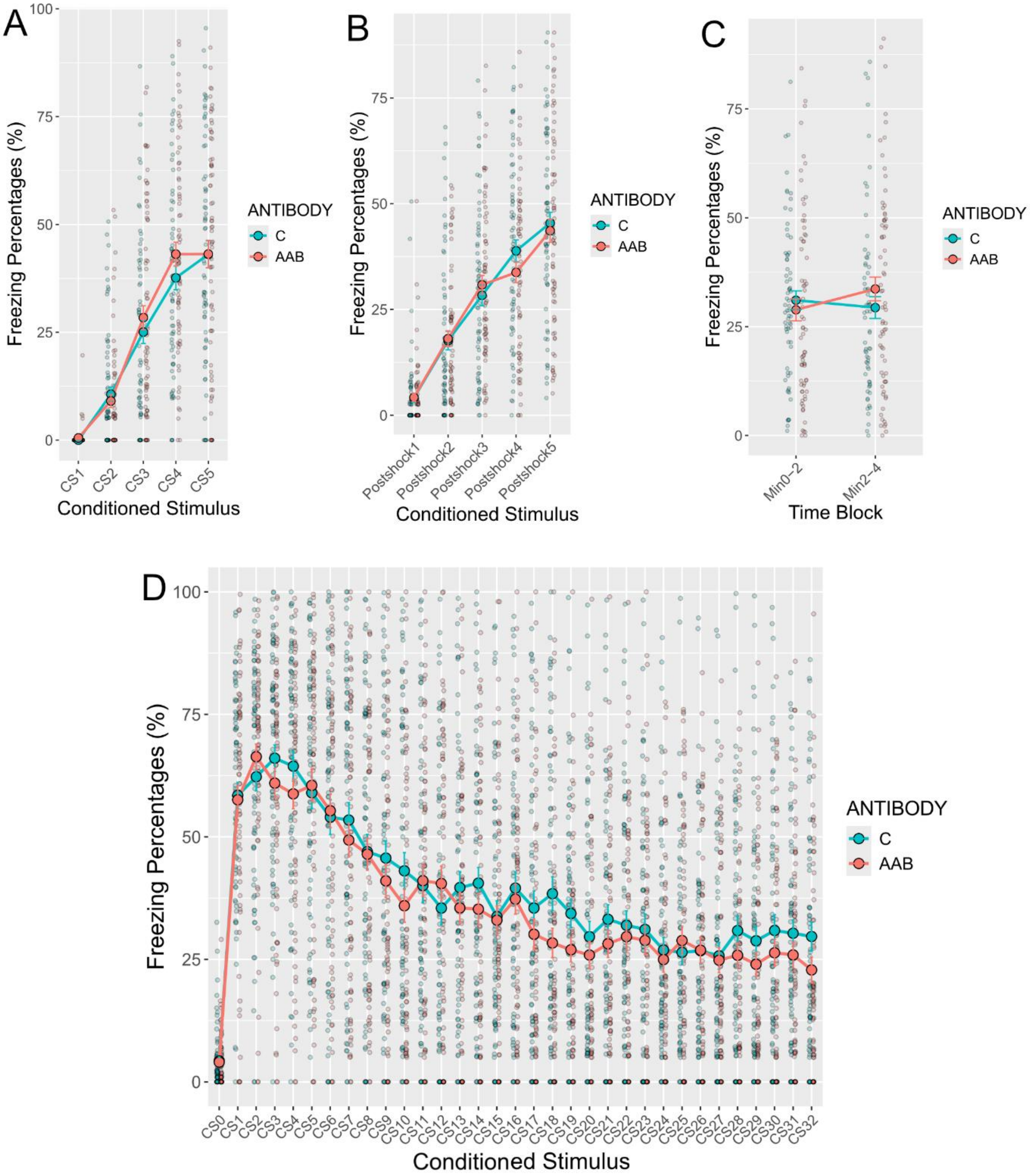

### Supplemental Table 1

**Suppl_Table 1. GAM Coefficients for Autoantibody, TBI, and Cognitive Outcomes (M 1)**

| Outcome | Autoantibody | TBI | Interaction |
| --- | --- | --- | --- |
| CPF_Accuracy | 0.982 (0.181) | -0.044 (0.865) | -0.153 (0.835) |
| CPW_Accuracy | 0.532 (0.404) | -0.396 (0.075)$^{+}$ | 1.204 (0.059)$^{+}$ |
| MEDF_Accuracy | 0.839 (0.225) | -0.244 (0.314) | 0.793 (0.252) |
| SVOLT_Accuracy | 0.082 (0.856) | -0.033 (0.837) | 0.234 (0.606) |
| PCET_Accuracy | 0.179 (0.220) | -0.072 (0.160) | 0.299 **(0.040)*** |
| CPT_Accuracy | 0.624 (0.727) | 0.211 (0.736) | -0.487 (0.786) |
| PMAT_Accuracy | -0.380 (0.503) | 0.611 **(0.002)**** | -1.430 **(0.012)*** |
| SLNB_Accuracy | 0.963 (0.054)$^{+}$ | 0.193 (0.268) | -0.431 (0.388) |
| GNG_Accuracy | 4.539 **(0.012)*** | -0.018 (0.977) | 0.836 (0.643) |
| SPVRT_Accuracy | 3.915 (0.283) | 0.026 (0.983) | -1.442 (0.693) |
| ER40_Accuracy | 0.144 (0.769) | -0.033 (0.850) | -0.121 (0.805) |
| SCTAP_Total | 4.875 (0.097)$^{+}$ | -1.114 (0.278) | 3.316 (0.259) |
| MPRAXIS_Efficiency | 0.027 **(0.045)*** | 0.004 (0.441) | -0.003 (0.850) |
| CPF_RT | -69.672 (0.212) | 19.772 (0.312) | -50.401 (0.368) |
| CPW_RT | -90.088 **(0.047)*** | 25.672 (0.105) | -67.326 (0.137) |
| MEDF_RT | -212.763 (0.068)$^{+}$ | 32.033 (0.431) | 11.239 (0.923) |
| SVOLT_RT | -71.331 (0.226) | 20.597 (0.318) | -43.738 (0.459) |
| PCET_RT | -15.894 (0.850) | 69.950 **(0.018)*** | -178.064 **(0.035)*** |
| CPT_RT | -2.664 (0.741) | 3.793 (0.178) | -9.659 (0.231) |
| PMAT_RT | -706.844 (0.497) | 299.542 (0.411) | 6.152 (0.995) |
| SLNB_RT | -18.602 (0.474) | 5.165 (0.570) | -15.309 (0.557) |
| GNG_RT | -4.745 (0.553) | 3.464 (0.215) | -11.880 (0.137) |
| SPVRT_RT | -581.262 (0.300) | 272.061 (0.166) | -834.188 (0.137) |
| MPRAXIS_RT | -32.482 (0.058)$^{+}$ | -2.609 (0.663) | 0.391 (0.982) |
| ER40_RT | -151.489 **(0.017)*** | 10.022 (0.651) | -7.221 (0.909) |

### Supplemental Table 2

**Suppl_Table 2. GAM Coefficients for Autoantibody, TBI, and Cognitive Outcomes (M3)**

| Outcome | Autoantibody | TBI | Interaction |
| --- | --- | --- | --- |
| CPF_Accuracy | 0.752 (0.311) | -0.059 (0.821) | -0.191 (0.796) |
| CPW_Accuracy | 0.224 (0.728) | -0.399 (0.078)$^{+}$ | 1.157 (0.073)$^{+}$ |
| MEDF_Accuracy | 0.377 (0.587) | -0.240 (0.325) | 0.744 (0.285) |
| SVOLT_Accuracy | 0.042 (0.927) | -0.052 (0.746) | 0.266 (0.560) |
| PCET_Accuracy | 0.143 (0.329) | -0.073 (0.157) | 0.285 (0.052)$^{+}$ |
| CPT_Accuracy | -0.401 (0.824) | 0.128 (0.839) | -0.379 (0.833) |
| PMAT_Accuracy | -0.669 (0.241) | 0.567 **(0.005)**** | -1.388 **(0.015)*** |
| SLNB_Accuracy | 0.717 (0.153) | 0.137 (0.437) | -0.371 (0.458) |
| GNG_Accuracy | 4.044 **(0.026)*** | -0.113 (0.859) | 0.720 (0.691) |
| SPVRT_Accuracy | 2.684 (0.461) | -0.075 (0.953) | -0.962 (0.792) |
| ER40_Accuracy | -0.001 (0.999) | -0.099 (0.569) | -0.037 (0.941) |
| SCTAP_Total | 4.126 (0.161) | -1.094 (0.289) | 3.080 (0.295) |
| MPRAXIS_Efficiency | 0.017 (0.214) | 0.003 (0.500) | -0.003 (0.810) |
| CPF_RT | -59.215 (0.293) | 10.801 (0.585) | -35.757 (0.526) |
| CPW_RT | -80.447 (0.078)$^{+}$ | 20.408 (0.202) | -63.155 (0.166) |
| MEDF_RT | -197.040 (0.093)$^{+}$ | 18.145 (0.659) | 31.901 (0.785) |
| SVOLT_RT | -79.766 (0.179) | 14.171 (0.496) | -38.693 (0.514) |
| PCET_RT | 10.260 (0.904) | 63.983 **(0.033)*** | -168.480 **(0.049)*** |
| CPT_RT | -0.810 (0.921) | 3.561 (0.212) | -9.225 (0.257) |
| PMAT_RT | -936.756 (0.372) | 221.513 (0.547) | 118.555 (0.910) |
| SLNB_RT | -17.689 (0.493) | 4.914 (0.587) | -16.081 (0.532) |
| GNG_RT | -3.164 (0.695) | 3.406 (0.229) | -11.667 (0.148) |
| SPVRT_RT | -734.203 (0.196) | 273.279 (0.170) | -856.717 (0.131) |
| MPRAXIS_RT | -19.102 (0.261) | -1.515 (0.799) | -0.405 (0.981) |
| ER40_RT | -136.957 **(0.032)*** | 9.719 (0.664) | 1.198 (0.985) |

### Supplemental Table 3

**Supplemental Table 3. Associations between autoantibody levels with physical traits**

| Outcome | Autoantibody | TBI | Interaction |
|---|---|---|---|
| **Height** | -1.174 (0.389) | -0.880 (0.067)+ | 1.821 (0.181) |
| **Weight** | -0.922 (0.652) | -0.981 (0.173) | 2.366 (0.247) |
| **Waist** | 1.406 (0.255) | -0.164 (0.706) | 1.115 (0.365) |
| **Bicep** | 0.558 (0.355) | 0.053 (0.805) | -0.028 (0.963) |
| **Systolic** | 1.714 (0.468) | -0.651 (0.435) | 2.724 (0.249) |
| **Diastolic** | 2.323 (0.180) | 0.037 (0.952) | -1.214 (0.484) |
| **BMI** | 0.093 (0.866) | -0.059 (0.761) | 0.266 (0.629) |

### Supplemental Table 4

**Supplemental Table 4. Three independent cohorts of Aicda mutant mice**

| | **Control Immunization** | | **P2 Immunization** | | |
|---|---|---|---|---|---|
| **Cohort** | Female | Male | Female | Male | **Total Mice** |
| 1 | 10 | 10 | 10 | 10 | 40 |
| 2 | 10 | 10 | 10 | 10 | 40 |
| 3 | 13 | 16 | 17 | 16 | 62 |
